# Psychometric Characterization of a Preoperative Self-Report Index of Modifiable Neurologic Reserve: Secondary Analysis of Existing Data from the Neurologic Stress & Recovery Index (NSRI) V2.5 Characterization Cohort of Adult Online Respondents

**DOI:** 10.64898/2026.12.28.26371523

**Authors:** Sandra Bargeron

**Affiliations:** Beyond Brain Health, LLC, Denver, Colorado, USA

## Abstract

**Background:** Surgery and anesthesia carry a recognized risk of acute and persistent neurologic change. Although this risk is most consistently associated with advanced age, reduced neurologic reserve also affects younger adults with high-exposure histories such as repetitive traumatic brain injury, and a growing share of the underlying risk is considered modifiable. The Neurologic Stress & Recovery Index™ (NSRI™) is a self-administered, pre-surgical instrument that quantifies modifiable neurologic reserve across five clinically distinct domains.

**Methods:** We describe the development of the NSRI and detail its score distribution in a cross-sectional, real-world cohort of 2,978 consented adults who completed the V2.5 instrument. The composite and its domains were summarized descriptively. Internal structure was examined using inter-domain rank correlation. The composite internal consistency was interpreted within a formative (clinimetric) measurement framework. This secondary analysis of existing de-identified data was determined exempt by WCG IRB. Reporting followed STROBE and COSMIN guidance.

**Results:** The NSRI composite was approximately normally distributed with a modest left skew (mean 64.3, SD 14.3; median 66; range 6–98). Respondents were distributed across all four interpretation bands: Strong (11.1%), Moderate (53.0%), Low (28.7%), and Critical (7.3%). More than one in three (36.0%) scored at or below 60. The five domains were largely independent (Spearman ρ 0.13–0.35; mean 0.25) with modest composite internal consistency (Cronbach’s α = 0.64), consistent with a formative structure of non-redundant contributors. Bounded interaction adjustments were applied to 854 respondents (28.7%). Consistent with its scoring design, the composite fell from a mean of 81.0 in respondents carrying no scored history contributor to 35.7 in those carrying eleven or more. Composite scores did not decline with age; the lowest scores and the highest share of Critical classifications occurred in respondents under 60, so in this sample, age alone did not mark those with the least measured reserve. Composite scores did not differ meaningfully by sex or between respondents with and without a pending procedure.

**Conclusions:** In a large real-world cohort, the NSRI distributes respondents across interpretable, action-oriented bands. It produces domains that carry distinct information, consistent with a formative model of neurologic reserve. These cross-sectional findings characterize the instrument. They do not diagnose or predict individual outcomes. The sample was self-selected, predominantly female, and limited to completers, and no outcome data were available. These findings establish the foundation for a prospective, outcome-anchored study.

## 1. Background and Introduction

### 1.1 The clinical problem: perioperative neurocognitive disorders

Surgery and anesthesia carry a recognized risk of acute and persistent changes in cognition. A 2018 nomenclature consensus brought the relevant syndromes under a common, clinically usable framework.^1^ Most prominently, postoperative delirium (POD) and longer-horizon decline are now grouped under perioperative neurocognitive disorders. In the same period, the American Society of Anesthesiologists Brain Health Initiative established perioperative brain health as a clear clinical priority rather than a secondary or incidental concern.^2^

These outcomes are considered common rather than rare. Of note, a 2025 systematic review and meta-analysis of older *non-cardiac* surgical patients estimated postoperative cognitive dysfunction in roughly 23% of patients at one week, 16% at one month, 10% at three months, and 3% at one year. These outcomes show that a substantial minority carry measurable deficits months after an otherwise successful procedure.^3^ Postoperative delirium is not a transient inconvenience either: its duration is an independent predictor of six-month mortality,^4^ and prior delirium is among the strongest predictors of future delirium as well as increased risk of dementia.^5–9^

These events also carry wider impacts. In a meta-analysis of older patients who were followed for an average of nearly two years after hospitalization, an episode of delirium was independently associated with roughly twice the risk of death (hazard ratio 1.95). They also showed higher rates of institutionalization (odds ratio 2.41) and a markedly elevated risk of incident dementia (odds ratio 12.52), even after adjusting for age, comorbidity, and illness severity.^10^ Institutionalization and new dementia are not temporary clinical endpoints; they constitute substantial losses of independence for patients and increased and sustained demands on the families and caregivers who support them.

The scale of exposure makes this a population-level concern rather than an individual misfortune. Surgery is among the most common major health events of later life: roughly 60% of people undergo at least one operation in their lifetime.^11^ Those most vulnerable to perioperative neurocognitive disorder, older adults, account for a disproportionate and rising share of that surgical volume.^12^ The economic impacts are correspondingly large. Postoperative delirium alone adds an estimated $44,291 in attributable health-care costs per affected patient in the year after surgery. This results in an annual healthcare cost of $32.9 billion in the United States. This economic burden, according to investigators, rivals the cost of care for cardiovascular disease and diabetes.^13^ More poignantly, the health conditions that these events accelerate increase the personal and socio-economic stakes. Dementia was estimated to cost the global economy $1.3 trillion in 2019, and this figure is projected to exceed $2.8 trillion by 2030.^14^ In the context of such significant socio-economic burdens, leaving the pre-surgical window unused is more than a missed clinical opportunity. It represents a significant measurable public health cost.

The population most affected is older adults, and age is the most consistently identified risk factor across the literature.^15,16^ The first large, long-term study of cognitive decline after *non-cardiac* surgery (ISPOCD1)^17^ anchored this concern more than two decades ago, and subsequent umbrella reviews have cataloged dozens of contributing factors layered on top of age.^15^ As the surgical population ages, the absolute burden of these outcomes increases.

A multicomponent intervention targeting six modifiable factors, including cognitive status, sleep, and mobility, reduced the incidence of delirium among hospitalized older adults in 1999, showing that a substantial portion of this burden is *preventable* instead of *inevitable*.^18^ The evidence that modifiable reserve protects the brain has existed since then. What has never existed is a way to measure it in the patient before the referral, and a system built to act on it in the weeks that remain.

### 1.2 A modifiable-risk paradigm and the construct of neurologic reserve

The dementia literature has reframed neurologic risk over the past decade from something largely fixed to something substantially modifiable. The Lancet Commission on dementia prevention concluded that a large share of dementia worldwide is attributable to modifiable risk factors. The number identified expanded from nine in 2017 to twelve in 2020 to fourteen in 2024, and now accounts for approximately 45% of cases in the 2024 report.^19–21^ These factors define the central organizing idea driving the NSRI and its application within the perioperative window.

A parallel logic holds for surgery. Much of the vulnerability that predisposes a patient to POD and postoperative cognitive dysfunction traces to factors that are either modifiable before an operation or, at a minimum, identifiable in advance: cardiometabolic control, anticholinergic or sedative medication burden along with polypharmacy, sleep/circadian disruption, specific lifestyle elements, and the cognitive and social reserve a patient brings to the operating room.^22–30^ Pre-existing neuroinflammatory load is increasingly implicated in the brain’s response to the surgical inflammatory challenge.^31^

Medication burden shows how much of this vulnerability goes unmeasured. Older adults commonly combine prescription drugs with over-the-counter products and dietary supplements; in a nationally representative U.S. sample, dietary supplement use among older adults rose from 51.8% to 63.7% between 2005 and 2011.^32^ Specific drug classes, particularly anticholinergic and sedative agents, have been linked to delirium and dementia,^22–24,33^ and cumulative instruments such as the Anticholinergic Risk Scale and the Drug Burden Index were developed to sum that exposure.^22,34^ While these instruments are informative, their scope and consistency are narrow. They score one or two pharmacologic properties additively, but they vary considerably in which drugs they count and how they weight them.^35^ No single scale is accepted as the standard,^36^ and their association with delirium has been consistent for some scales and inconclusive for others.^33^ These scales also omit mechanisms with established relevance to cognition, such as the reduction in vitamin B12 caused by long-term metformin, proton-pump inhibitor, or H2-receptor antagonist use, which can lead to neurologic and cognitive dysfunction.^37^ There is, as a result, no routinely used method for characterizing the combined effect of a patient’s full medication, over-the-counter, and supplement list on the brain before surgery.

Neurologic reserve unifies these threads, and newer research discusses it as a key factor driving outcomes.^38^ Cognitive reserve theory, alongside the broader brain-reserve literature, provides a framework for understanding why two patients exposed to the same surgical and anesthetic stress can have divergent outcomes.^39^

People with greater reserve appear less vulnerable to perioperative brain insults and may show better cognitive outcomes afterward. The clinical opportunity is clear. The pre-surgical interval is a window in which modifiable contributors can be identified and, where feasible, strengthened. However, acting on that opportunity requires first the ability to measure reserve in a way that identifies what can be changed.

Preoperative augmentation of reserve has also been tested directly. In a randomized trial of adults aged 60 years and older undergoing major non-cardiac surgery, application-delivered cognitive exercise was associated with a reduced incidence of postoperative delirium among participants meeting minimum adherence. It showed fewer delirium cases among those who completed more hours of exercise, a pattern seen in secondary rather than primary analyses; the primary intention-to-treat comparison did not reach statistical significance.^40^ This result points in two directions: it suggests that the brain’s reserve can be strengthened before surgery, and it also suggests that the main obstacle is getting patients to do the work, not whether the approach works.

### 1.2a A high-risk population hidden in plain sight: neurologic reserve deficits from repetitive traumatic brain injury in military and contact-sport populations

The modifiable-risk paradigm described above is most often applied to aging adults, whose neurologic reserve erodes through accumulated cardiometabolic burden, pharmacologic exposure, and the gradual loss of cognitive and social reserve across decades. That focus on older adults is accurate but incomplete, because it leaves out a large and much younger group whose neurologic reserve may already be depleted, often without their knowing it.

In some respects, this group’s reserve deficit is more urgent: people who carry significant histories of traumatic brain injury (TBI) from military service or contact-sport participation. The present v2.5 cohort does not include a meaningful number of these individuals, so the rationale below is offered as an extension of the instrument’s modifiable-reserve logic; the population itself is a priority for prospective work in §4.7.

The exposure is large. An estimated 449,026 U.S. service members sustained at least one TBI between 2000 and 2021, 82% of them mild,^41^ and roughly two-thirds of U.S. veterans report at least one TBI during service.^42^ Repeat injury is common, not the exception.^43^ In the Millennium Cohort Study of nearly 28,000 members, about 31% reported one or more lifetime TBIs, with a clear dose-response relationship between the number of injuries and the burden of post-concussive symptoms; those with four or more lifetime TBIs carried more than twice the symptom burden of members with none.^44^ Contact sport reproduces the pattern: roughly 300,000 sports-related TBIs occur in the United States each year,^45^ a high-school football player may sustain on the order of 650 head impacts in a single season,^46^ and imaging has detected white-matter change and poorer verbal learning in collegiate athletes after a single season even without a diagnosed concussion.^47^ In a 2023 study of 152 deceased contact-sport athletes under age 30, chronic traumatic encephalopathy pathology was present in 41.4%, most of whom had competed only at the high-school or collegiate level.^48^ Furthermore, these same groups also have surgery more often than their peers: service members develop osteoarthritis at higher rates than age-matched civilians, and contact-sport athletes frequently undergo ligament reconstruction followed by further procedures, so the pre-surgical window recurs throughout their adult lives (§4.7).

TBI history functions as a neurologic reserve bottleneck. Cognitive reserve theory, which underlies the NSRI Brain & Social Reserve domain (D5), holds that the brain’s ability to withstand and recover from injury depends on a store of efficiency and backup capacity built up over a lifetime.^38,39^ Growing evidence links this reserve to recovery after surgery: a 2023 study found higher preoperative Cognitive Reserve Index scores associated with less delayed neurocognitive recovery after major non-cardiac surgery (odds ratio 0.938; 95% CI 0.891–0.988),^49^ and higher pre-morbid cognitive capacity has been associated with lower odds of postoperative delirium.^50,51^

Repetitive TBI depletes this exact reserve, with each injury adding neuroinflammatory and axonal burden so that pre-existing load acts as a “first hit” that amplifies the brain’s response to the inflammatory challenge of surgery, a two-hit model.^31,52^ Retired contact-sport athletes presenting with cognitive and behavioral symptoms after repetitive head impact are already a recognized clinical population.^53^ Where the NSRI frames surgery and anesthesia as the stressor to be absorbed, TBI history represents a prior reduction in absorptive capacity, a depleted account from which reserve must be drawn at the moment of perioperative stress.

These deficits are easy to miss. The populations are young, and because age is the most consistently identified perioperative risk factor,^15^ clinicians may not think to ask about neurologic risk in a young veteran or a former collegiate athlete, even though accumulated TBI can reduce neurologic reserve in a way that correlates with those in older populations, thus aging the brain. TBI is also widely under-reported: in one survey of 1,381 adults with a TBI, 42% had not sought medical care,^54^ and below the professional level of sport, no standardized concussion record exists, so a patient may reach surgery with years of cumulative exposure and no documentation of it. Finally, the deficit is clinically silent until stressed. The Mini-Mental State Examination and the Montreal Cognitive Assessment are built to detect existing deficit, not to measure remaining reserve,^55,56^ so a young veteran with several prior TBIs and a normal screen is not low-risk; instead, they are a high-risk patient with a well-compensated presentation that current tools cannot distinguish. The NSRI’s self-administered, patient-reported format, its Bottleneck Index™ history items in particular, is positioned to surface exactly this history.

### 1.3 The measurement gap: what current pre-surgical assessment does and does not capture

Preoperative brain health is recommended practice but is rarely measured. Guidelines from the American College of Surgeons and the American Geriatrics Society recommend preoperative cognitive assessment of older surgical patients,^57^ and the American Society of Anesthesiologists Brain Health Initiative has identified perioperative brain health as a clinical priority.^2^ In a survey of U.S. anesthesiologists, however, more than 80% of respondents reported that preoperative screening for frailty or dementia, postoperative delirium screening, and preoperative geriatric consultation occurred in fewer than 10% of their cases.^58^ In a multicenter analysis of 908,158 relevant records, a preoperative cognitive screen was documented in 0.89% and a postoperative delirium screen in 13.6%.^59^ Outside research settings, the brain is rarely measured before surgery or tracked after it, and no routine pathway exists to prepare it.

The standardized instruments currently in routine use were not built for this task. Cognitive screening tools such as the Mini-Mental State Examination and the Montreal Cognitive Assessment are designed to detect existing impairment. These tools are clinician-administered, brief, and designed to flag existing deficits rather than quantify the modifiable reserve of a patient who is currently cognitively intact.^55,56^ Frailty indices are similarly clinician-facing risk-stratification tools that predict adverse outcomes well but do not return a structured, modifiable-factor profile to the patient.^29,60^

These tools share three features that limit their usefulness before surgery. First, they focus on existing deficits or predicted outcomes rather than reserve. Next, they depend on a clinician to administer them, so assessment happens only when a clinician has the time and training to give them during a visit. This helps explain why preoperative cognitive screening is so rarely documented in practice, and it means the patient cannot complete the assessment at home, earlier, or more than once. Lastly, they are typically applied late in the pathway, at or near the preoperative evaluation, which leaves little time to act on what they reveal. None gives the patient results in advance or provides a quantified, actionable profile of the modifiable contributors to their own neurologic reserve.

This is the gap the NSRI was built to address. No widely available pre-surgical instrument lets patients measure their own modifiable neurologic reserve. None covers all the evidence-based domains at once, and none returns a profile that the patient and clinician can use before surgery. It may also help bridge the specialist-generalist gap through offering non-anesthesia providers a clearer guide for pre-surgical discussions.

Measuring what is already lost is a different task from measuring what can still be strengthened. The latter is the missing opportunity in the pre-surgical window.

### 1.4 The Neurologic Stress & Recovery Index (NSRI): construct and instrument

The NSRI operationalizes a single construct: neurologic reserve and recovery resilience, the brain’s capacity to absorb and recover from neurologic stressors, estimated before injury occurs. It is a self-administered digital assessment that yields a single composite score on a 0–100 scale, with higher scores indicating greater estimated reserve and recovery capacity.

The composite is built from five clinically constructed, evidence-weighted domains: Cardiometabolic Health (D1), Medication & Pain Burden (D2), Sleep & Circadian Health (D3), Lifestyle Factors (D4), and Brain & Social Reserve (D5). The Bottleneck Index then attenuates these domains with a bounded, history-based modifier that captures prior events such as anesthesia complications, head trauma, autonomic-recovery history, and neuroinflammatory history. Each item and domain was selected and weighted based on its published relationship to perioperative neurologic risk. The instrument is supported by an internal reference library of more than 125 peer-reviewed sources, of which the works cited in this report are a subset selected for direct relevance to the analyses presented here.

Structurally, the NSRI is a clinimetric (formative) composite rather than a reflective psychometric scale: its domains aggregate clinically distinct contributors selected for their evidence-based relationships to perioperative risk, rather than interchangeable indicators of a single latent trait. This framing, fully developed in Section 2.10, has direct consequences for how the instrument should be evaluated. The empirical structure reported in Section 3 bears out these factors. By design, the large majority of scored items, roughly four in five, represent potentially modifiable factors. This is intentional and consistent with the instrument’s focus on factors the patient can modify before surgery.

Two boundaries are stated at the outset and maintained throughout. First, the NSRI quantifies modifiable reserve; it is not a diagnostic instrument and does not predict surgical, anesthetic, cognitive, or post-surgical outcomes. Second, the prospective association between reserve and post-surgical outcomes is assessed using a separate, forward-looking instrument currently under development. The Post-Surgical Neurologic Recovery Index (PSNRI™) will develop these concepts but is currently outside the scope of this report.

### 1.5 Objectives of this report

This report characterizes, in a large, consented community sample, the empirical behavior of NSRI V2.5 within a measurement-property framework: the distribution of its composite score and its interpretation bands; the distributions and internal structure of its five constituent domains; and the prevalence of Bottleneck Index contributors. As background, it also summarizes how the instrument was developed across versions V2.0 through V2.5, including the domain architecture and the rescaling corrections that normalize domain contributions to a common 0–100 composite.

The scope of this study is deliberately bounded. This research presents a cross-sectional characterization reported in accordance with the STROBE statement for cross-sectional studies.^61^ The measurement-property elements follow the COSMIN methodology.^62^ It is not a predictive validity study, and no linkage to clinical outcomes is claimed. Criterion and predictive validity are reserved for the prospective PSNRI outcome arm. Consistent with that staging, the authors do not claim outcome validation, and they do not disclose the proprietary scoring coefficients, such as item weights, rescaling constants, the Bottleneck Index formula, and the interaction-penalty values. This paper reports the score’s empirical behavior and composition, not its internal coefficients.

## 2. Methods

### 2.1 Study design

This study is a cross-sectional, observational characterization of a self-administered digital health assessment and its composite score, reported in accordance with the STROBE statement for cross-sectional studies^61^ and, for measurement-property elements, the COSMIN methodology.^62^ The objective was to characterize, in a consented community sample, the distribution and interpretation banding of the Neurologic Stress & Recovery Index (NSRI) composite score, the distributions and internal structure of its five constituent domains, and the prevalence of its history-based modifier, within a pre-specified measurement-property framework. The study did not assess predictive validity against post-surgical outcomes; prospective outcome linkage is handled by a separate instrument (the PSNRI) and is not reported here.

### 2.2 Setting and data source

Data were obtained from NSRI Version 2.5, a web-based instrument administered by a self-hosted survey platform (LimeSurvey) on a private, access-restricted virtual private server. Assessments included in this analysis were completed between 19 March and 28 June 2026. Survey recruitment occurred through Beyond Brain Health’s owned audience channels, such as organic social media, email, and the company website. Participation was open to self-selected respondents, not clinician-referred, and uncompensated.

### 2.3 Participants and eligibility

Participant eligibility was self-attested at consent. Respondents were required to be at least 18 years of age and able to provide informed consent. The instrument targets adults anticipating or considering surgery, although enrollment did not require a scheduled procedure. As recruitment was conducted through the company’s own audience, the sample is self-selected and does not represent a probability sample of any defined surgical population. This limitation is addressed throughout the interpretation and detailed in the Discussion.

### 2.4 Ethical conduct and data governance

Participation required affirmative informed consent (“I Agree”) presented before any item. The consent disclosed the assessment’s educational and research-oriented purpose; the categories of personal and health-related information collected; that de-identified, aggregated responses may be used to improve and study the instrument; and that identifiable information is removed and combined with other records before any research use. The consent further stated that Beyond Brain Health is not a covered entity under the

U.S. Health Insurance Portability and Accountability Act (HIPAA). NSRI data collection, however, follows HIPAA-aligned data privacy and protection practices as a professional standard: data are not sold or rented, responses are processed on secure infrastructure with a contractually bound third-party processor, and records are retained for up to 12 months unless earlier deletion is requested. The consent specified a minimum age of 18 years. It also states that completing the consent form does not establish a clinician–patient relationship and that the results are not diagnostic and do not predict surgical outcomes, anesthesia complications, cognitive decline, or recovery performance.

The data were collected during routine assessment operations rather than as a prospectively designed research study and were not subject to institutional review board (IRB) oversight at the time of collection. Before analysis for publication, the study protocol (Version 1.0) was submitted to WCG IRB, which determined that this secondary analysis of an existing de-identified dataset is exempt under 45 CFR 46.104(d)(4) (tracking number 20264149). Before providing any record to the author, the data custodian, an independent contractor with no role in analysis or reporting, removed direct identifiers (name and email address), platform identifiers, identifying free text, and exact submission timestamps. No key links the analytic dataset to respondent identity, the author has had no access to the identifiable source records, and no respondent was contacted. Preliminary descriptive analyses were conducted before the protocol was written and informed its design; all results reported here use the 2,978-record analytic dataset defined in the protocol.

### 2.5 Instrument development (version lineage)

The NSRI was developed iteratively across versions V2.0 through V2.5. The instrument comprises five clinically constructed domains: (D1) Cardiometabolic Health, (D2) Medication & Pain Burden, (D3) Sleep & Circadian Health, (D4) Lifestyle Factors, and (D5) Brain & Social Reserve. The Bottleneck Index, a separate scoring metric derived from the patient’s own historical data, attenuated these factors. Items were selected and weighted based on their published relationship to perioperative neurologic risk. By design, most scored items represent potentially modifiable factors. Successive versions of the NSRI expanded condition coverage based on a growing body of perioperative literature. For example, V2.4 added metabolic, thyroid, autonomic-recovery, and neuroinflammatory-history items, and applied a domain-rescaling correction to ensure domain contributions normalize to a common 0–100 composite scale. NSRI V2.5 inherits these corrections.

An earlier development cohort (NSRI V2.2, or “research cohort” of approximately 2,062 completers) informed item refinement and expansion in each domain under an earlier consent that did not establish research use on the same footing as the V2.5 consent described in §2.4. Accordingly, the NSRI V2.2 cohort contributes only to the development narrative, and this paper reports no statistics derived from it. All quantitative results below derive exclusively from the consented V2.5 sample.

#### Domain composition and clinical rationale

Each domain aggregates clinically distinct, literature-supported contributors to perioperative neurologic risk, summarized below. Item-level weights remain proprietary, but the constructs derive from the published evidence base, and their description provides evidence of content validity rather than disclosure of scoring.

*D1 Cardiometabolic Health:* modifiable vascular and metabolic status, including blood-pressure and glycemic control and related metabolic and thyroid factors, that bears on cerebrovascular integrity and the brain’s resilience to surgical stress.^19–21^

*D2 Medication & Pain Burden:* anticholinergic and sedative exposure, benzodiazepine use, polypharmacy, and chronic-pain history, pharmacologic contributors with established links to delirium and longer-term cognitive risk.^22–24^

*D3 Sleep & Circadian Health:* sleep duration and quality, circadian disruption, and sleep-disordered breathing such as obstructive sleep apnea, each linked to dementia risk and postoperative delirium.^25–27^

*D4 Lifestyle Factors:* modifiable behaviors such as physical activity and alcohol use associated with neurodegenerative risk. It is the most dispersed domain and has the widest discriminating range in this sample.^28^

*D5 Brain & Social Reserve:* cognitive and social reserve (education, cognitive engagement, social connection, and sensory factors such as hearing) that buffers the brain against insult. Unlike D1–D4, this domain reflects largely stable reserve rather than factors readily modifiable within the pre-surgical window.^30,38,39^

### 2.6 The instrument: scoring and proprietary status

The NSRI produces a single composite score on a 0–100 scale, with higher scores indicating greater estimated neurologic reserve and recovery capacity. The composite is calculated from the five domain scores, combined and normalized to the 0–100 range, then adjusted by a bounded set of evidence-based interaction penalties for clinically high-risk domain combinations (capped at −6 points). The score is further modified by the Bottleneck Index, a bounded, history-based modifier. The analyses in this report use the final score after applying all modifiers. The specific item weights, domain rescaling constants, the functional form and coefficients of the Bottleneck Index, and the interaction-penalty values are proprietary and not disclosed. Therefore, this paper reports only the empirical behavior and composition of the score, not its internal coefficients. Scores are reported and interpreted using four pre-specified bands: Strong (81–100), Moderate (61–80), Low (41–60), and Critical (0–40) (Table 2). The instrument quantifies modifiable reserve and is not a diagnostic tool; it does not predict clinical outcomes.

These interaction penalties operationalize well-documented clinical compounding impacts in which co-occurring exposures increase perioperative neurologic risk beyond their separate contributions. Examples include sleep disruption combined with sedative or pain-medication burden,^25–27^ and polypharmacy in older adults.²²,²³ The specific combinations, thresholds, and point values remain proprietary; only the bounded aggregate effect (capped at −6 points) and prevalence in this cohort are reported.

### 2.7 Bottleneck Index contributor selection and content validity

The ten history-based contributors that inform the Bottleneck Index were selected based on established associations with reduced neurologic reserve or heightened perioperative neurocognitive vulnerability, consistent with the content-validity requirements for a formative composite under COSMIN. Each contributor is included because the published literature supports its relevance as a distinct source of vulnerability; in keeping with the instrument’s proprietary status (§2.6), the points each contributor carries, their ranges, and how contributors combine are not disclosed. The selection of contributors is therefore justified on published evidence, whereas their weighting is proprietary. The evidence supporting each contributor is summarized in Table 7 and presented alongside the contributor-carriage data in §3.6; the highest-prevalence and highest-impact contributors are discussed further in §4.4.

### 2.8 Variables and measures

Captured variables included self-reported demographics (age range, biological sex, highest level of education completed), surgical context (where applicable: procedure type, scheduling, expected duration), and the domain items underlying D1–D5 and the history sections that feed the Bottleneck Index. The primary variable for this report is the NSRI composite score. Secondary variables are the interpretation band, the five domain subscores (D1–D5), the presence of at least one Bottleneck Index contributor, and the presence of an interaction penalty. Head trauma is used as an umbrella term for this contributor because it combines concussion, traumatic brain injury (TBI), and subconcussive impact, which differ in severity and in the location and extent of injury. The head-injury item records severity (one concussion, multiple concussions, or moderate to severe TBI), and those counts are reported in §3.6; the questionnaire does not capture injury location. A respondent carried head trauma if they reported any of the following: one or more concussions, or a moderate to severe TBI, on the head-injury item; or, on the impact item, a hit to the head where the brain felt it moved or shook, an unexpected blow to the head, whiplash, regular soccer heading for a season or longer, years of contact sport, or regular exposure to explosions, blasts, or heavy machinery.

### 2.9 Analytic sample definition

The analytic sample comprised respondents who reached the final page of the assessment and for whom a numeric composite score was generated (n = 2,978). Partial responses that did not reach completion were excluded. No completion proportion is reported; the rationale is given in §2.11.

### 2.10 Statistical analysis

Analyses followed the analysis plan in the study protocol, with findings summarized at both the composite and domain levels. Continuous scores are summarized using the mean and standard deviation (SD), median, interquartile range (IQR), and range. Skewness was assessed to characterize the direction and degree of distributional asymmetry. Categorical variables, including demographic characteristics, interpretation bands, and the presence of predefined risk factors, are summarized as counts and percentages. Floor and ceiling effects are defined as 15% or more of respondents at a domain’s minimum or maximum. Contributor prevalences are reported with 95% Wilson confidence intervals. Table cells representing fewer than 11 respondents are suppressed. Item-level response distributions and missingness are reported in Supplementary Table S1. Female and male respondents were compared descriptively on the composite and each domain using Hedges’ g with 95% confidence intervals and the Mann–Whitney U test, with p-values Holm-adjusted across that family of six comparisons; respondents who preferred not to state their sex (n = 16) were excluded from this comparison. For the age-band comparison, we obtained a 95% confidence interval for η² from 2,000 bootstrap resamples. Respondents reporting a scheduled procedure were described as an exploratory subgroup.

Measurement-property evaluation (COSMIN framework). The NSRI is structured as a clinimetric (formative) composite. Its domains aggregate clinically distinct contributors: cardiometabolic status, medication burden, sleep, lifestyle, and reserve. Each domain was selected for its literature-supported relevance to perioperative neurologic risk and is interpreted as a distinct clinical contributor, rather than an interchangeable indicator of a single latent trait. For formative composites, internal-consistency coefficients (Cronbach’s α, McDonald’s ω) are not the primary evidence of quality and can be misleading if applied to the composite as a whole, because the component factors are not expected to covary. The evaluation therefore prioritizes content validity and a structural description of the domain architecture. A group comparison is presented as known-groups evidence only when the grouping variable does not enter the composite calculation. Benchmark and predictive validity will be established prospectively against post-surgical neurologic recovery via the PSNRI outcome arm.

Consistent with this approach, the composite Cronbach’s α and inter-domain correlations are presented below as descriptive indicators of the composite structure and not as formal claims of reliability. Internal-consistency reliability is treated as a quality criterion only for subscales designed to operate as reflective measures.

Domain-level analyses use the instrument’s computed domain subscores and the Bottleneck Index as recorded in the assessment data. The scoring chain reconciles internally (the five domain subscores sum to the base reserve in all records). Internal structure is described by inter-domain rank correlations (Spearman) and a composite internal-consistency coefficient (Cronbach’s α across the five domains), interpreted in light of the formative framing above. Per-item reliability for any reflective sub-scale is reserved for a dedicated psychometric analysis.

### 2.11 Missing data and attrition

The analytic dataset includes only completed assessments; partial responses that did not reach the final page were not retained for analysis. Non-completion in multi-page self-administered instruments is typically non-random. This report did not compare completers and non-completers on baseline characteristics, as pre-completion item data were not analyzed. A completion proportion is not reported. The analytic export was drawn at a fixed point, whereas the count of initiated sessions on a continuously available instrument advances thereafter; a ratio formed from a later denominator and this frozen numerator would not describe a single sample and is therefore omitted rather than approximated. The analytic cohort is accordingly defined by the completion criterion above rather than as a proportion of initiations. The combination of self-selected recruitment and the completion requirement limits generalizability, as discussed in the Discussion section. Fewer than 11 respondents selected both a qualifying condition and the mutually exclusive “none of these” option within the neuroinflammatory infection history item. We retained these responses as carriers under the question-level carriage definition reported in Table 5 (459 respondents) and treated them as non-carriers under the instrument’s exclusive-option scoring logic (454 respondents). This accounts for the difference between the reported carriage count and the scored contributor count for that item. In a sensitivity analysis treating these records as carriers, the cohort mean composite was unchanged (64.29) and band proportions changed by no more than 0.1 percentage point (Moderate 53.0% to 52.9%). Among completers, item-level missingness reflected the questionnaire’s conditional display rules: every item shown to all respondents had fewer than 11 non-responses, and items shown conditionally (for example, recovery after a prior surgery, shown only to the 2,797 respondents reporting one) are summarized in Supplementary Table S1.

A data-quality review in July 2026 identified a contributor labeled “functional frailty” in an earlier draft of the contributor table. The label did not correspond to any item in the NSRI V2.5 questionnaire. Its reported count (454 respondents) matched the neuroinflammatory infection history item, which was already reported under its correct name, and the row was removed. In a sensitivity analysis, recomputing the contributor-count analysis from the ten V2.5 contributors alone reproduced the distribution of contributor counts and the mean composite in each group in Table 9 (no contributor: n = 63, mean 81.0; ten contributors: n = 100, mean 44.3).

### 2.12 Software and score reconstruction

Analyses were conducted in Python 3 using pandas, NumPy, and SciPy.

Two components of the production scoring chain are applied downstream of the survey platform and are not carried in the platform’s exported result fields. We reconstructed both from the authored scoring specification and applied them uniformly to every record before analysis.

First, the platform’s stored aggregate for D3 (Sleep & Circadian Health) exceeded the sum of its own component item scores in 2,866 records (96.2%), by a mean of 1.58 points. D3 was therefore rebuilt from its component items for all records, and the base, modified, and final scores were recomputed from the rebuilt value; the stored aggregate was not used. The correction lowered the cohort mean composite from 66.33 to 64.89 before interaction penalties and moved 241 records into a lower interpretation band. Its direction is conservative: corrected scores are lower rather than higher.

Second, the bounded interaction penalties described in §2.6 are computed downstream of the platform and exported as zero in the result fields. We reconstructed them from the authored rule set and applied them to the final score. A penalty was incurred by 854 records (28.7%), lowering the cohort mean from 64.89 to 64.29. Individual results were not reissued to respondents following either correction. The instrument is not diagnostic and provides no clinical recommendation; no care decision depended on the delivered score, and re-contact was judged to carry greater potential for confusion and distress than benefit. All figures reported here are the corrected values.

We checked the reconstructed scoring arithmetic against the platform-computed scores using the platform’s own inputs and reproduced them exactly for all 2,124 records that incurred no interaction penalty. The difference between the reported scores and the platform-computed scores therefore arises from the corrected D3 input, not from the scoring formula. All statistics in this report use the reconstructed final score. Figures recomputed directly from the raw export without both corrections will be systematically higher and will not match those reported here.

## 3. Results

### 3.1 Participant flow

The analytic cohort comprised the 2,978 respondents who completed the V2.5 assessment and generated a composite score between 19 March and 28 June 2026; partial responses that did not reach the final page were not analyzed.

### 3.2 Sample characteristics

Table 1 summarizes the sample characteristics. The cohort was predominantly older, with 1,680 respondents (56.4%) aged 65 years or older, which is the age range most associated with postoperative neurocognitive disorders and where age is the most consistently identified risk factor in the literature.^5,15^ The sample was 87.8% female (n = 2,615) and highly educated, with 60.8% holding at least a four-year degree.

**Table 1.**
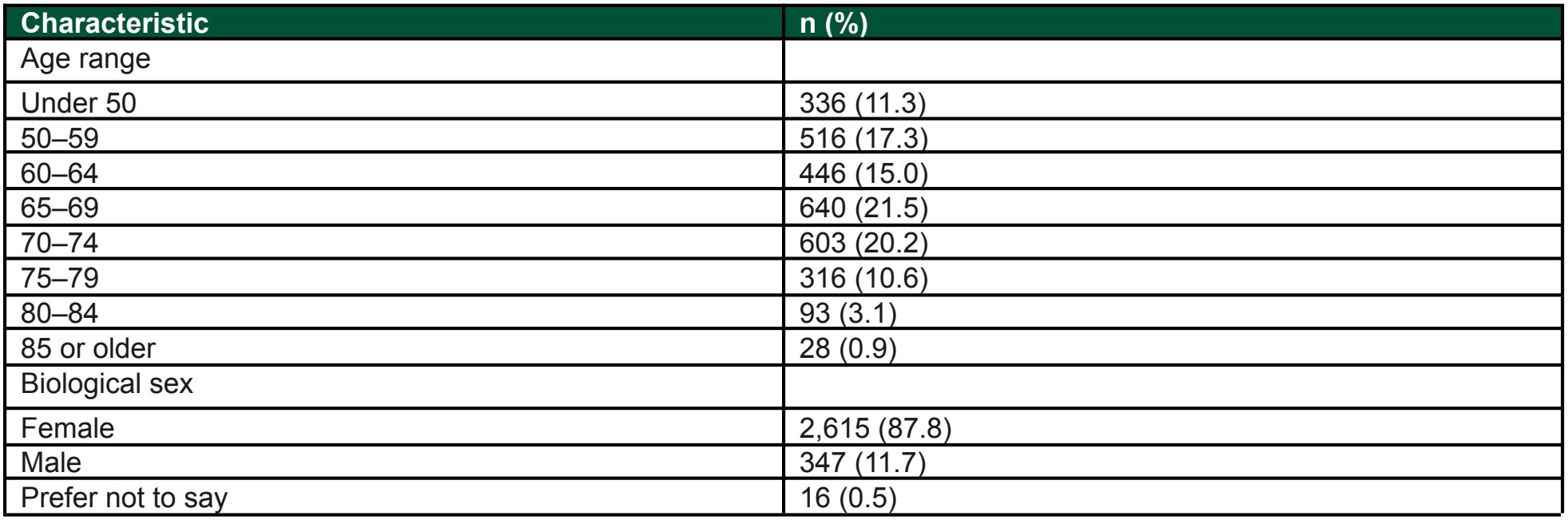
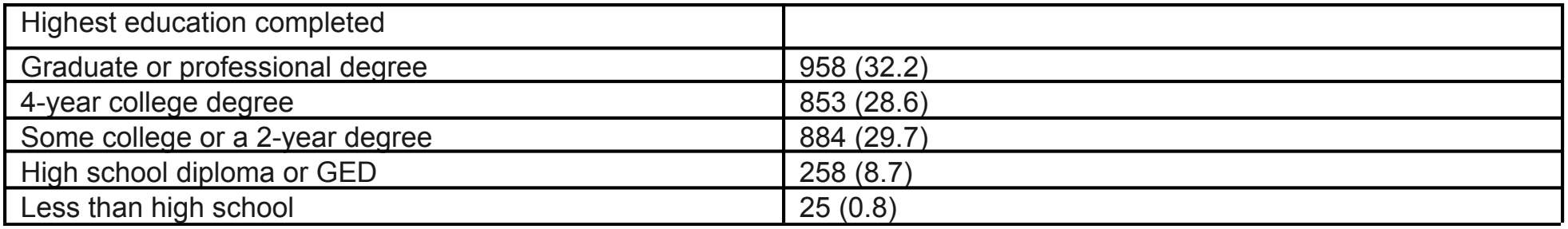
Sample characteristics of the consented V2.5 analytic cohort (n = 2,978). Percentages are of the analytic sample.

| **Characteristic** | **n (%)** |
|---|---|
| Age range |  |
| Under 50 | 336 (11.3) |
| 50–59 | 516 (17.3) |
| 60–64 | 446 (15.0) |
| 65–69 | 640 (21.5) |
| 70–74 | 603 (20.2) |
| 75–79 | 316 (10.6) |
| 80–84 | 93 (3.1) |
| 85 or older | 28 (0.9) |
| Biological sex |  |
| Female | 2,615 (87.8) |
| Male | 347 (11.7) |
| Prefer not to say | 16 (0.5) |
| Highest education completed |  |
| Graduate or professional degree | 958 (32.2) |
| 4-year college degree | 853 (28.6) |
| Some college or a 2-year degree | 884 (29.7) |
| High school diploma or GED | 258 (8.7) |
| Less than high school | 25 (0.8) |

### 3.3 NSRI composite score distribution

The mean NSRI composite was 64.3 (SD 14.3); median 66; IQR 56–75; range 6–98. The distribution was modestly left-skewed (skewness −0.57), denoting a tail of lower-scoring respondents. By pre-specified band (Table 2), 11.1% scored Strong, 53.0% Moderate, 28.7% Low, and 7.3% Critical. More than one in three respondents (36.0%; n = 1,071) scored at or below 60 (in the Low or Critical bands). 854 respondents (28.7%) incurred interaction penalties for clinically high-risk domain combinations (capped at −6 points), which are reflected in the scores reported here. Applying those adjustments shifted the mean composite score from 64.9 (without modification) to 64.3, as reported, representing a cohort-level change of −0.6 points. These adjustments concentrated the effect among already lower-scoring respondents: 90 respondents (3.0%) were reclassified into a lower interpretation band, and the Critical band increased from 5.7% to 7.3%.

**Table 2.**
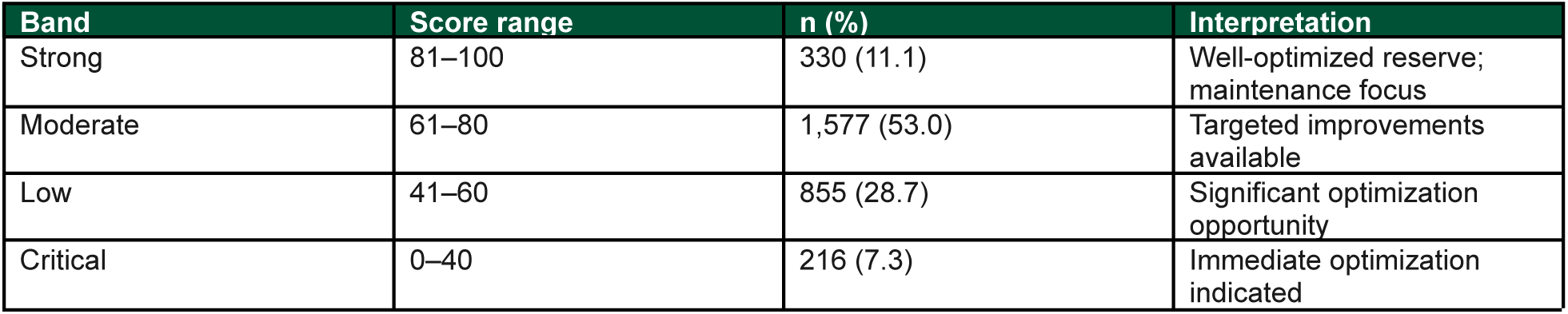
NSRI composite scores by pre-specified interpretation band (n = 2,978). Band labels and interpretive descriptors are properties of the instrument design.

| **Band** | **Score range** | **n (%)** | **Interpretation** |
|---|---|---|---|
| Strong | 81–100 | 330 (11.1) | Well-optimized reserve; maintenance focus |
| Moderate | 61–80 | 1,577 (53.0) | Targeted improvements available |
| Low | 41–60 | 855 (28.7) | Significant optimization opportunity |
| Critical | 0–40 | 216 (7.3) | Immediate optimization indicated |

### 3.4 Domain-level results

Table 3 presents domain subscore distributions. The five domains are scored on distinct internal, evidence-weighted scales; therefore, absolute magnitudes are not directly comparable across domains. Interpretation focuses on distributional shape and inter-domain structure. The Medication & Pain domain (D2) showed a strong ceiling effect, with 60.3% of respondents receiving the maximum score. This pattern is consistent with a community sample in which many participants reported low medication exposure and relatively low pain burden. The Lifestyle domain (D4) was the most dispersed (SD = 4.4) and the only domain that could take net-negative values, indicating the widest discriminating range in this sample. All domains demonstrated varying degrees of left skew.

**Table 3.** NSRI domain subscore distributions (n = 2,978). Domains are scored on differing internal, evidence-weighted scales; absolute magnitudes are not directly comparable across domains.

| **Domain** | **Mean (SD)** | **Median (IQR)** | **Skewness** |
|---|---|---|---|
| D1 Cardiometabolic Health | 16.6 (3.2) | 17 (15–19) | −0.71 |
| D2 Medication & Pain Burden | 17.7 (3.7) | 20 (16–20) | −1.78 |
| D3 Sleep & Circadian Health | 14.5 (3.6) | 15 (12–18) | −0.57 |
| D4 Lifestyle Factors | 12.2 (4.4) | 12 (9–16) | −0.34 |
| D5 Brain & Social Reserve | 10.5 (2.8) | 11 (9–12) | −0.02 |

### 3.5 Internal structure and reliability

Inter-domain rank correlations were uniformly low to modest (Spearman ρ = 0.13–0.35; mean ρ = 0.25; Table 4), and the composite internal-consistency coefficient across the five domains was α = 0.64. Although this pattern is suboptimal for a reflective scale, it is consistent with the NSRI’s formative composite structure, in which domains capture distinct contributors to perioperative neurologic vulnerability rather than interchangeable indicators of a single latent trait. Because the domains represent clinically distinct contributors to neurologic vulnerability, they are not expected to strongly covary. Low inter-domain correlations therefore support the formative structure of the NSRI, indicating that each domain contributes non-redundant information rather than reflecting the same underlying trait. Internal-consistency reliability is not the primary quality criterion for this instrument. For this reason, the most relevant evidence is content validity, known-groups discrimination, and prospective criterion validity through the PSNRI. Overall, the observed pattern is consistent with the clinimetric framework described in §2.10.

**Table 4.** Inter-domain Spearman rank correlations (n = 2,978). Mean ρ = 0.25; composite Cronbach’s α across the five domains = 0.64: the expected signature of a formative composite of non-redundant contributors.

|  | **D1** | **D2** | **D3** | **D4** | **D5** |
|---|---|---|---|---|---|
| D1 | – |  |  |  |  |
| D2 | 0.18 | – |  |  |  |
| D3 | 0.35 | 0.30 | – |  |  |
| D4 | 0.33 | 0.21 | 0.29 | – |  |
| D5 | 0.21 | 0.13 | 0.23 | 0.25 | – |

### 3.6 Bottleneck Index factor carriage

A large majority of respondents carried at least one history-based contributor to the Bottleneck Index, the bounded modifier that attenuates the composite score for prior events associated with reduced neurologic reserve (for example, prior anesthesia reaction, head trauma, or autonomic-recovery history). Across the cohort, 2,834 respondents (95.2%) had a Bottleneck Index above zero, and the index averaged 0.279 (bounded at a maximum of 1.0). Table 5 reports the ten clinical contributors and their carriage prevalence. Prevalences reflect clean question-level carriage (any qualifying response, with all “none of these” options excluded); head trauma combines the head-injury item (concussion or TBI) with the head-impact item and is defined in §2.8. Per-item point values and the functional form of the index remain proprietary and are not reported here.

**Table 5.**
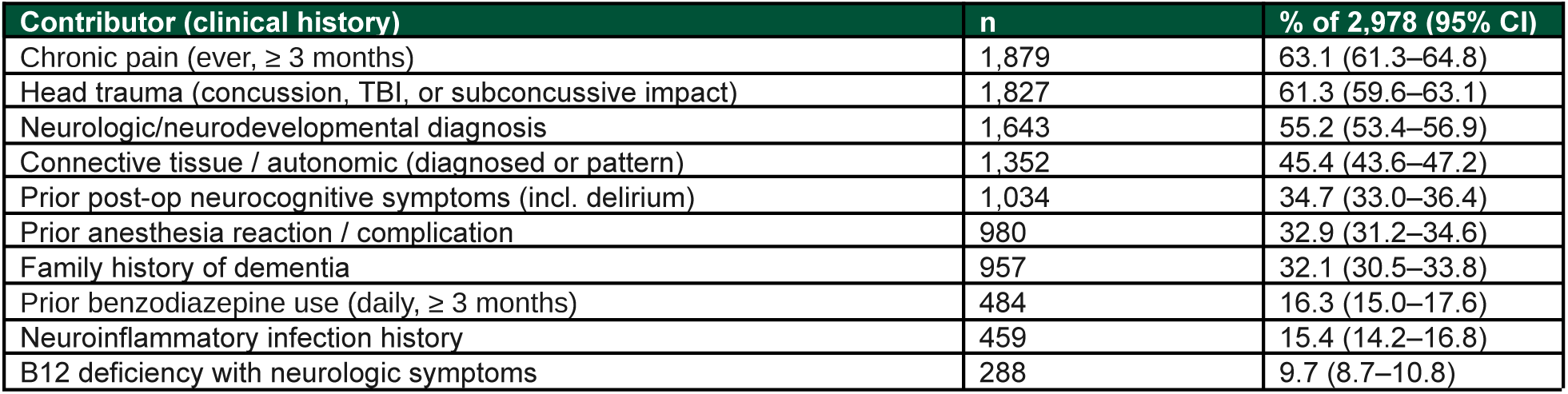
Bottleneck Index contributor carriage in the analytic cohort (n = 2,978). Prevalence is the share of the cohort carrying each contributor under a clean question-level definition; 95% Wilson confidence intervals are shown in parentheses. Family history of dementia includes 81 respondents who answered Unknown/Adopted. Per-item weights are not reported.

| **Contributor (clinical history)** | **n** | **% of 2,978 (95% CI)** |
|---|---|---|
| Chronic pain (ever, ≥ 3 months) | 1,879 | 63.1 (61.3–64.8) |
| Head trauma (concussion, TBI, or subconcussive impact) | 1,827 | 61.3 (59.6–63.1) |
| Neurologic/neurodevelopmental diagnosis | 1,643 | 55.2 (53.4–56.9) |
| Connective tissue / autonomic (diagnosed or pattern) | 1,352 | 45.4 (43.6–47.2) |
| Prior post-op neurocognitive symptoms (incl. delirium) | 1,034 | 34.7 (33.0–36.4) |
| Prior anesthesia reaction / complication | 980 | 32.9 (31.2–34.6) |
| Family history of dementia | 957 | 32.1 (30.5–33.8) |
| Prior benzodiazepine use (daily, ≥ 3 months) | 484 | 16.3 (15.0–17.6) |
| Neuroinflammatory infection history | 459 | 15.4 (14.2–16.8) |
| B12 deficiency with neurologic symptoms | 288 | 9.7 (8.7–10.8) |

Head trauma carriage was decomposed into the head-injury item (concussion or TBI; 997; 33.5%), the head-impact item (1,575; 52.9%), and the combined definition (1,827; 61.3%). On the head-injury item, 635 respondents (21.3%) reported one concussion with full recovery, 256 (8.6%) multiple concussions, and 106 (3.6%) a moderate to severe TBI. The head-impact item does not record severity. Although chronic pain marginally exceeded head trauma on raw prevalence, head trauma is the contributor of principal interest for the present argument (§1.2a, §4.7) because of its co-occurrence profile, described next.

#### Contributor co-occurrence

Because the contributors rarely occur in isolation, we examined how many of the seven major clinical-history categories (head trauma, neurologic/neurodevelopmental diagnosis, connective-tissue/autonomic, prior post-op neurocognitive symptoms, anesthesia reaction, family dementia, and neuroinflammatory infection) each respondent carried; the finer medication, metabolic, and functional contributors were excluded so that a near-universal item would not dominate the count. Table 6 shows the distribution. Most respondents carried several categories at once: 90.9% carried at least one, 71.6% at least two, and 51.7% three or more, with a mean of 2.77 categories per respondent.

**Table 6.** Co-occurrence of the seven major clinical-history categories (n = 2,978). Counts reflect the number of categories carried per respondent.

| **Risk-history categories carried (of 7)** | **n** | **%** |
|---|---|---|
| 0 | 272 | 9.1 |
| 1 | 574 | 19.3 |
| 2 | 593 | 19.9 |
| 3 | 522 | 17.5 |
| 4 | 425 | 14.3 |
| 5 or more | 592 | 19.9 |

The pattern was especially pronounced for head trauma. Of respondents carrying head trauma, only 11.6% carried it in isolation; the remaining 88.4% carried at least one additional category, and roughly 69% carried two or more. Head trauma and nothing else among the seven categories described just 7.1% of the cohort (212 respondents), and respondents with no other history at all, not even prior surgery, represented 1.1% (32). Head trauma therefore rarely presents as an isolated signal: in roughly nine of ten who carry it, it marks a stacked-burden profile that a multi-domain instrument is positioned to identify and that single-factor screening would miss.

**Table 7.**
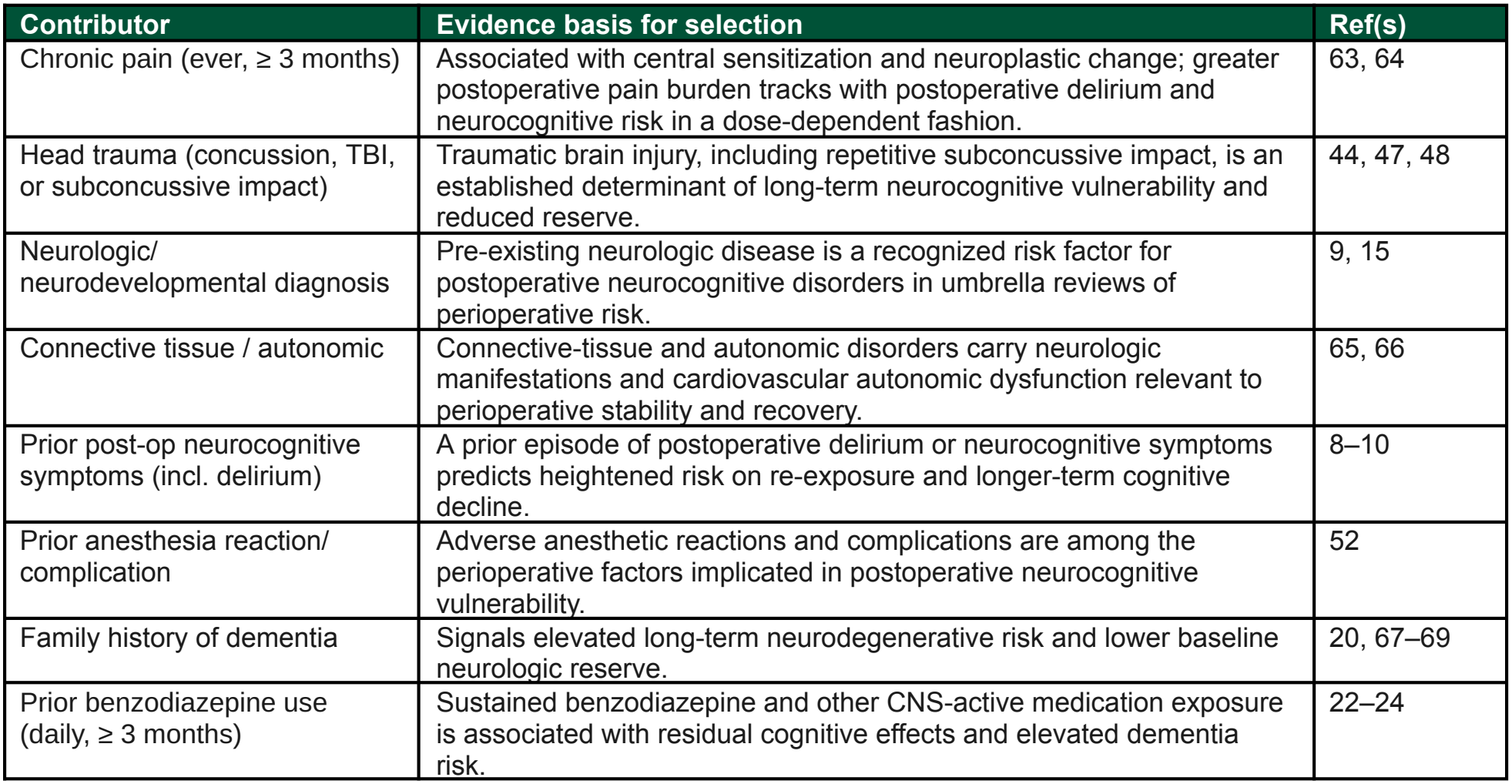
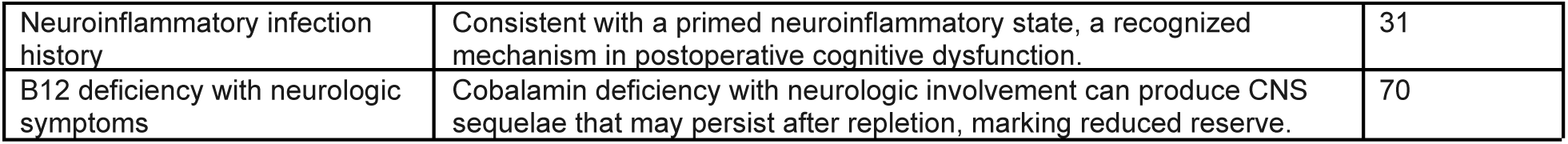
Evidence basis for Bottleneck Index contributor selection (content validity, n = 10 contributors). Each contributor is included on the basis of its established association with reduced neurologic reserve or perioperative neurocognitive vulnerability; per-contributor point values and weights are proprietary and are not shown.

| **Contributor** | **Evidence basis for selection** | **Ref(s)** |
|---|---|---|
| Chronic pain (ever, ≥ 3 months) | Associated with central sensitization and neuroplastic change; greater postoperative pain burden tracks with postoperative delirium and neurocognitive risk in a dose-dependent fashion. | 63, 64 |
| Head trauma (concussion, TBI, or subconcussive impact) | Traumatic brain injury, including repetitive subconcussive impact, is an established determinant of long-term neurocognitive vulnerability and reduced reserve. | 44, 47, 48 |
| Neurologic/ neurodevelopmental diagnosis | Pre-existing neurologic disease is a recognized risk factor for postoperative neurocognitive disorders in umbrella reviews of perioperative risk. | 9, 15 |
| Connective tissue / autonomic | Connective-tissue and autonomic disorders carry neurologic manifestations and cardiovascular autonomic dysfunction relevant to perioperative stability and recovery. | 65, 66 |
| Prior post-op neurocognitive symptoms (incl. delirium) | A prior episode of postoperative delirium or neurocognitive symptoms predicts heightened risk on re-exposure and longer-term cognitive decline. | 8–10 |
| Prior anesthesia reaction/ complication | Adverse anesthetic reactions and complications are among the perioperative factors implicated in postoperative neurocognitive vulnerability. | 52 |
| Family history of dementia | Signals elevated long-term neurodegenerative risk and lower baseline neurologic reserve. | 20, 67–69 |
| Prior benzodiazepine use (daily, ≥ 3 months) | Sustained benzodiazepine and other CNS-active medication exposure is associated with residual cognitive effects and elevated dementia risk. | 22–24 |
| Neuroinflammatory infection history | Consistent with a primed neuroinflammatory state, a recognized mechanism in postoperative cognitive dysfunction. | 31 |
| B12 deficiency with neurologic symptoms | Cobalamin deficiency with neurologic involvement can produce CNS sequelae that may persist after repletion, marking reduced reserve. | 70 |

### 3.7 Distribution of modifiable opportunity across domains

To show where the cohort’s modifiable opportunity is concentrated, we expressed each domain’s mean subscore as a percentage of its attainable maximum, which makes domains on different internal scales comparable. The gap between that percentage and the maximum represents the average room for improvement. Room for improvement was greatest in Lifestyle (D4; 39% of the maximum unattained) and Sleep & Circadian Health (D3; 28%), followed by Cardiometabolic Health (D1; 24%). Medication & Pain Burden (D2) showed the least room for improvement (12%), reflecting the low medication and pain burden in this community sample, with 60.3% of respondents at the domain ceiling. Brain & Social Reserve (D5) showed the largest nominal gap (42%) but is interpreted differently: it reflects largely fixed cognitive and social reserve rather than factors modifiable within the pre-surgical window. In sum, the actionable opportunity in this cohort is concentrated in the lifestyle, sleep, and cardiometabolic domains, the contributors most amenable to pre-surgical optimization, whereas the reserve domain marks comparatively stable inter-individual differences rather than addressable targets (Table 8).

**Table 8.** Per-domain attainment and modifiable room for improvement (n = 2,978). Attainment is the mean subscore as a percentage of each domain’s attainable maximum; average room for improvement is the complement. D5 reflects largely stable reserve rather than pre-surgically modifiable opportunity.

| **Domain** | **Mean % of max attained** | **Avg. Room for Improvement** | **Modifiable pre-surgically** |
|---|---|---|---|
| D1 Cardiometabolic Health | 76% | 24% | Yes |
| D2 Medication & Pain Burden | 88% | 12% | Yes (limited room) |
| D3 Sleep & Circadian Health | 72% | 28% | Yes |
| D4 Lifestyle Factors | 61% | 39% | Yes |
| D5 Brain & Social Reserve | 58% | 42% | Largely fixed (reserve) |

### 3.8 Composite behavior across accumulated history

Respondents were grouped by the number of scored Bottleneck Index contributors they carried, and the mean composite was examined across groups (Table 9). Because the scoring formula lowers the composite for each contributor a respondent carries, lower scores in groups with more contributors are partly built into the instrument’s design. These results therefore describe scoring behavior and are not presented as evidence about the construct. Respondents carrying no scored contributor averaged 81.0, and the mean declined across groups to 35.7 among those carrying eleven or more (groups of 11 to 15 were pooled because of small cell sizes), with no reversal across the range. The pattern confirms that the history-based modifier operated as specified across the full cohort.

**Table 9.** Mean NSRI composite by number of scored Bottleneck Index contributors carried (n = 2,978). Counts of 11 to 15 contributors are pooled because of small cell sizes. Per-item point values and the functional form of the index are proprietary and are not reported.

| **Scored contributors carried** | **n** | **Mean composite** |
|---|---|---|
| 0 | 63 | 81.0 |
| 1 | 228 | 77.1 |
| 2 | 380 | 73.6 |
| 3 | 426 | 71.6 |
| 4 | 432 | 67.5 |
| 5 | 424 | 63.8 |
| 6 | 293 | 60.6 |
| 7 | 223 | 56.4 |
| 8 | 181 | 51.5 |
| 9 | 135 | 50.0 |
| 10 | 100 | 44.3 |
| 11–15 | 93 | 35.7 |

Two architectural correlations describe the same scoring behavior. The Bottleneck Index was strongly and inversely related to the composite (Pearson r = −0.745; 95% CI −0.761 to −0.729), and the unmodified base reserve score was strongly and positively related to the composite (r = +0.938; 95% CI +0.933 to +0.942). The composite therefore moves with both inputs in the expected directions: upward with reserve and downward with accumulated history. The Critical band (composite at or below 40) concentrated this burden. The 216 respondents (7.3%) in that band carried a mean Bottleneck Index of 0.691, roughly 2.5 times the cohort mean of 0.279, and averaged a composite of 33.7. The lowest-scoring respondents were thus distinguished not by a single deficit but by the density of co-occurring history the instrument is built to register.

The same scoring behavior was examined for two perioperative history items, both of which are Bottleneck Index contributors. Respondents were cross-classified by prior post-operative neurocognitive symptoms (including delirium) and prior anesthesia reaction (Table 10). Those carrying neither averaged 69.4. A prior post-operative neurocognitive episode alone was associated with a mean of 59.3 (10.2 points lower), a prior anesthesia reaction alone with 64.8 (4.6 points lower), and carrying both with 54.3 (15.1 points lower). The two histories showed additive separation, and respondents carrying both had the lowest mean of the four groups, consistent with the stacked-burden pattern observed throughout the cohort. Because both items enter the composite calculation, this comparison is not presented as known-groups evidence.

**Table 10.** Mean NSRI composite by co-occurrence of prior post-operative neurocognitive symptoms and prior anesthesia reaction (n = 2,978). Δ is the difference in mean composite relative to respondents carrying neither history.

| **Perioperative history** | **n** | **Mean composite** | **Δ vs neither** |
|---|---|---|---|
| Neither | 1,650 | 69.4 | ref. |
| Prior post-operative neurocognitive only | 348 | 59.3 | −10.2 |
| Prior anesthesia reaction only | 294 | 64.8 | −4.6 |
| Both | 686 | 54.3 | −15.1 |

### 3.9 Composite scores by age band

Because age is the single most consistently cited risk factor for perioperative neurocognitive disorders, composite scores were examined across the eight pre-specified age bands (Table 11). The composite did not decline with age. If anything, mean scores rose slightly across the bands (linear slope +0.99 per band; R^2^ 0.014; ANOVA F = 8.44, p < 0.001; η2 = 0.020, 95% CI 0.012–0.033; Spearman ρ = +0.104), spanning a narrow range of 61.2 to 66.9 across the full age spectrum. The age trend, though statistically detectable in a sample of this size, was negligible in magnitude. Age enters the composite through one interaction penalty, so this comparison is descriptive and is not presented as known-groups evidence.

**Table 11.** NSRI composite scores by age band (n = 2,978). Percentages are within each band. The proportion classified Critical is highest in the youngest bands. Cells representing fewer than 11 respondents are suppressed (—).

| **Age band** | **n** | **Mean** | **SD** | **% ≤ 60** | **% Critical** |
|---|---|---|---|---|---|
| Under 50 | 336 | 61.5 | 15.4 | 42.9 | 11.3 |
| 50–59 | 516 | 61.2 | 15.9 | 44.8 | 11.6 |
| 60–64 | 446 | 64.3 | 14.6 | 35.7 | 8.3 |
| 65–69 | 640 | 66.2 | 13.8 | 32.2 | 5.2 |
| 70–74 | 603 | 65.4 | 13.3 | 33.0 | 5.0 |
| 75–79 | 316 | 65.7 | 12.3 | 31.6 | 4.4 |
| 80–84 | 93 | 66.9 | 11.2 | 22.6 | — |
| 85 or older | 28 | 64.7 | 13.1 | 39.3 | — |

In this sample, the pattern ran opposite to the age-based expectation. The lowest mean composites and the highest share of Critical classifications occurred in the youngest bands, not the oldest. Respondents under 60 carried roughly 11% Critical classification, compared with 4 to 5% among those aged 65 to 79. More than four in ten respondents under 60 scored at or below 60, versus roughly a third of those aged 65 and above; the mean composite of respondents under 60 was lower than that of respondents aged 65 and above by a small standardized margin (Hedges’ g = −0.32, 95% CI −0.40 to −0.24). In this self-selected cohort, the lowest measured reserve was concentrated among younger adults, the group that age-based pre-surgical screening is least likely to flag. Because the sample is self-selected, this describes the cohort rather than a population difference. This observation underlies the concern raised in §1.2a and developed in §4.7.

### 3.10 Additional analyses specified in the study protocol

Floor and ceiling effects. Only the Medication & Pain Burden domain (D2) met the 15% criterion, with 1,797 respondents (60.3%) at its maximum. No other domain had 15% or more of respondents at either bound (largest: Cardiometabolic Health, 2.5% at its maximum), and fewer than 11 respondents scored at the composite minimum or maximum.

#### Comparison by sex

Female (n = 2,615) and male (n = 347) respondents had nearly identical composite scores (mean 64.2 versus 64.9; Hedges’ g = −0.05, 95% CI −0.16 to 0.06; Holm-adjusted p = 1.0) and similar band distributions (Critical 7.1% versus 8.9%; Table 12). Of the five domains, only Cardiometabolic Health differed beyond a negligible margin, being lower among women (16.5 versus 17.4; g = −0.27, 95% CI −0.38 to −0.16; Holm-adjusted p < 0.001). Because this domain includes an item displayed only to female respondents (polycystic ovary syndrome), the difference partly reflects the item set and is not presented as known-groups evidence. With 347 male respondents, estimates for men carry wider uncertainty.

**Table 12.** NSRI composite and domain scores by sex, mean (SD). Hedges’ g is female minus male. Respondents who preferred not to state their sex (n = 16) are excluded. Holm-adjusted p-values: Cardiometabolic Health < 0.001; all others 1.0.

| **Score** | **Female (n = 2,615)** | **Male (n = 347)** | **Hedges’ g (95% CI)** |
|---|---|---|---|
| Composite | 64.2 (14.2) | 64.9 (14.6) | −0.05 (−0.16 to 0.06) |
| D1 Cardiometabolic Health | 16.5 (3.3) | 17.4 (2.9) | −0.27 (−0.38 to −0.16) |
| D2 Medication & Pain Burden | 17.7 (3.6) | 17.4 (4.0) | 0.08 (−0.03 to 0.19) |
| D3 Sleep & Circadian Health | 14.5 (3.6) | 14.4 (3.7) | 0.03 (−0.08 to 0.14) |
| D4 Lifestyle Factors | 12.2 (4.4) | 11.9 (4.6) | 0.06 (−0.05 to 0.18) |
| D5 Brain & Social Reserve | 10.5 (2.8) | 10.6 (3.1) | −0.03 (−0.15 to 0.08) |

#### Exploratory subgroup

pending procedure. This analysis is exploratory and hypothesis-generating only. In total, 1,273 respondents (42.7%) reported a scheduled procedure (within 2 weeks, 395; 2 to 4 weeks, 333; 1 to 3 months, 399; more than 3 months, 146), and 1,705 (57.3%) reported that no procedure was yet scheduled. Composite scores were the same in both groups (mean 64.3, SD 13.9, median 66, IQR 56–75 versus mean 64.3, SD 14.6, median 66, IQR 55–75; Hedges’ g = 0.00, 95% CI −0.07 to 0.07). Among respondents with a scheduled procedure, 10.3% scored Strong, 53.3% Moderate, 30.0% Low, and 6.4% Critical.

## 4. Discussion

### 4.1 Principal findings

In a large real-world cohort (n = 2,978) of adults who completed a self-administered, pre-surgical neurologic assessment, the NSRI composite was approximately normally distributed with a modest left skew (mean 64.3, SD 14.3; median 66; skewness −0.57). Respondents were distributed across all four interpretation bands, with most in the Moderate (53.0%) and Low (28.7%) ranges; a smaller group fell into the Strong (11.1%) band, and a distinct tail represented the Critical (7.3%) band. The five domains were largely independent of one another (Spearman ρ 0.13–0.35; mean ρ = 0.25), and composite internal consistency was modest (Cronbach’s α = 0.64). A large majority of respondents carried at least one history-based contributor to the Bottleneck Index. Taken together, the instrument spreads a general, pre-surgically interested population across interpretable, action-oriented bands while preserving distinct information within each domain.

### 4.2 Interpreting the internal structure: a formative, not reflective, composite

The most important interpretive point concerns the low inter-domain correlations and the modest composite α. In a conventional reflective psychometric scale, items are interchangeable indicators of a single latent trait, and high internal consistency is expected and desirable. The NSRI is not built that way. It is a clinimetric (formative) composite in which the five domains are clinically distinct contributors to neurologic reserve rather than interchangeable reflections of a single underlying factor.^62^ Under this model, low-to-modest inter-domain correlation is the expected and appropriate result, not a deficiency. For example, a person can carry strong cardiometabolic health together with a heavy anticholinergic burden, or excellent sleep alongside a history of head trauma. If the domains were highly correlated, they would be redundant, and the composite would carry less clinical information, not more. The modest α of 0.64 should therefore be interpreted as consistent with a formative structure composed of distinct, non-redundant contributors. Standard reliability targets for reflective scales are not the primary benchmark for evaluating this type of composite. This framing is stated in the study protocol, and the measured correlation structure is consistent with it.

The contributor-count gradient (§3.8) should be read with care. Bottleneck Index contributors lower the composite through the scoring rules, so a composite that falls as contributors accumulate is partly produced by design. The gradient confirms that the history-based modifier operated as specified, but it is not independent evidence about the construct. Known-groups evidence for the NSRI requires groupings that do not enter the composite calculation, and that evidence is reserved for future work, including the prospective PSNRI study.

### 4.3 The composite distribution in clinical context

The distribution of composite scores across interpretation bands suggests that the instrument captures meaningful, modifiable variation within a health-engaged population, rather than clustering respondents into a single tier. The concentration in the Moderate and Low bands is consistent with the central hypothesis of the modifiable-risk paradigm as presented in the literature. In other words, most adults approaching surgery carry some addressable neurologic burden, raising the relevant clinical question of which domains can be strengthened rather than whether decline is inevitable.^19,38,39^ The Critical tail marks the subset with the greatest density of modifiable contributors and, by the instrument’s logic, the most room for optimization.

This measures reserve, oriented toward what can still be built, and it is a different task from the deficit- and outcome-oriented screening that established cognitive instruments perform.^55,56^ The NSRI quantifies modifiable neurologic reserve; it does not diagnose any condition or predict any individual perioperative outcome.

The domain results support this reading. Room for improvement was concentrated in the lifestyle, sleep, and cardiometabolic domains (§3.7), the areas patients can most realistically change before surgery, whereas the brain and social reserve domain reflects capacity that is largely fixed. This pattern is consistent with the instrument’s design intent (that roughly four in five scored items represent potentially modifiable factors) and gives the composite a directly actionable interpretation rather than a purely descriptive one.

These findings sit alongside, rather than in competition with, existing work on preoperative cognitive intervention. Cognitive prehabilitation acts on a single construct and has shown benefit contingent on adherence.^40^ The present results address a prior and different question: which modifiable contributors are present in a given individual, and where the available room for improvement lies. Because preoperative time and patient effort are finite, the observation that modifiable opportunity is unevenly distributed across domains (§3.7) is directly relevant to how such interventions might be targeted. That proposition is not tested here and is stated as a rationale for the instrument’s design, not as evidence of effect.

### 4.4 Bottleneck Index factor carriage

The high prevalence of at least one history-based Bottleneck Index contributor is consistent with the wider literature on modifiable perioperative and dementia-related risk, which indicates exposures such as anticholinergic and sedative burden, and sleep disturbance are common and clinically meaningful in older adults.^22,25,29^ This pattern supports the rationale for a history-sensitive multiplier that adjusts the composite when a recognized burden is present. Consistent with its proprietary status, the internal architecture and weighting of the Bottleneck Index are not disclosed here. The present report characterizes its prevalence and behavior at the cohort level rather than its construction.

The contributors carried most widely in this cohort are also among those with the strongest evidentiary basis. Head trauma, including concussion, TBI, and repetitive subconcussive impact, is an established determinant of long-term neurocognitive vulnerability and reduced reserve,^44,47,48^ and its near-ubiquitous co-occurrence with other risk categories (§3.6) is consistent with the stacked-burden profile the instrument is designed to identify. Chronic pain, the most prevalent contributor, is associated with central sensitization, and greater postoperative pain burden tracks with postoperative neurocognitive risk in a dose-dependent manner.^63,64^ A prior episode of postoperative delirium or neurocognitive symptoms is among the strongest signals of subsequent vulnerability and longer-term cognitive decline.^8,10^ These selection rationales (Table 7) address the central content-validity question for a formative composite (why these contributors) while the weighting that combines them remains proprietary.

### 4.5 Strengths

This study has several strengths. First, it draws on a large cohort who completed the assessment in a real-world setting, showing how the instrument performs outside a tightly controlled research environment. Next, the domains are clinician-constructed and evidence-weighted against a referenced literature base, rather than assembled from convenience items. The analysis followed a written plan in the study protocol reviewed by WCG IRB, and the formative interpretive framework is stated explicitly. Lastly, we independently reconstructed the production scoring logic used in the live assessment pipeline in analytic code and reconciled it against the exported cohort data. That audit identified a discrepancy in the stored D3 aggregate, which we corrected before analysis and report in full in §2.12; all statistics in this report use the corrected values rather than the scores the platform returned at the time of completion. Auditing and disclosing operational scoring at this level of detail is uncommon for an instrument of this type, and it is the basis on which the descriptive claims presented here should be judged.

### 4.6 Limitations

Several factors limit the interpretation of the results. Most importantly, the study is cross-sectional: it contains no perioperative outcome data; therefore, no predictive, prognostic, or diagnostic claim can be made. The associations between composite or domain scores and any clinical outcome remain untested in this report. Next, participants reported their own health information and confirmed their own eligibility. Because these responses were not verified against clinical records, some answers may reflect imperfect recall or the way participants chose to describe their health history. Participants also chose to take part after being reached through the sponsor’s own channels. Because respondents were disproportionately older and female, the findings should be interpreted with caution when applying them to broader, unselected surgical populations. In particular, the cohort did not include a meaningful number of younger individuals with high head-trauma exposure such as military service members and contact-sport athletes, so the instrument’s behavior in those populations, taken up as a future direction in §4.7, is not characterized here.

Another limitation is that the scoring weights and the Bottleneck Index algorithm are proprietary and not disclosed, which constrains fully independent replication; this is mitigated, but not eliminated, by open reporting of the score distributions, reliability statistics, and reproduced scoring behavior. The head-trauma contributor combines concussion, TBI, and subconcussive impact; severity is recorded only for the head-injury item, and injury location is not captured. In addition, the assessment was administered only once, which means this report could not evaluate score stability over time or sensitivity to change. Lastly, because the NSRI is designed as a clinimetric composite, factor-based analyses used for reflective scales were not appropriate for this report.

### 4.7 Future directions

These results form a descriptive foundation rather than an endpoint. The next step is a prospective, outcome-anchored study using the companion post-surgical instrument, the Post-Surgical Neurologic Recovery Index (PSNRI), designed to capture recovery across defined post-operative time points. Linking a pre-surgical baseline to subsequent recovery would allow future work to examine whether baseline reserve relates to recovery trends; that question is explicitly outside the scope of the present cross-sectional report and is stated here only as a direction, not a finding. Given the adherence-dependent effect observed in preoperative cognitive intervention, such a design should capture intervention exposure and adherence alongside outcome, so that recovery can be interpreted against what was actually undertaken in the pre-surgical window. Future research should evaluate score stability over time, sensitivity to change, and performance in a more representative sample. Peer review is an important next step, and the prospective study will undergo its own IRB review. More broadly, this work aims to move the field beyond deficit-based screening and toward clinician-authored, outcome-anchored measurement of modifiable neurologic reserve.

The age findings (§3.9) carry a direct screening implication. Age is the most consistently cited risk factor for perioperative neurocognitive disorders, and pre-surgical risk assessment often leans on it as a proxy. In this cohort, the proxy pointed the wrong way: the lowest composites and the highest share of Critical classifications fell among respondents under 60, not among the oldest. Screening that triages by age alone would have concentrated attention on the bands with comparatively more reserve while overlooking the younger respondents who measured lowest. A direct measurement of modifiable reserve may identify such individuals where an age threshold does not; whether this holds in unselected surgical populations requires prospective study. This is not an argument that age is irrelevant; it is an argument that age is insufficient, and that a measured profile adds information a demographic cutoff cannot.

A particularly high-value direction is to extend the NSRI to the military and contact-sport populations described in §1.2a. The case for prioritizing them is not only that their TBI histories deplete reserve, but that their youth makes that reserve unusually recoverable. Unlike advanced age, a fixed contributor, the modifiable NSRI domains (cardiometabolic health, medication and pain burden, sleep and circadian health, and lifestyle) remain broadly actionable in younger adults, and reserve itself responds to physical activity, cognitive engagement, social connection, sleep, and cardiometabolic improvement. A young veteran or former athlete who scores Low or Critical because of head-trauma-related Bottleneck attenuation therefore has wide modifiable room for improvement across D1–D4 and, critically, years for gains to compound. The same history that makes these patients high-risk also makes them high-yield for the kind of pre-surgical optimization the instrument is designed to direct.

These are also among the most surgically active adults in the country, so the pre-surgical window is not a rare event but a recurring one. Service members carry roughly 50% higher rates of osteoarthritis than age-matched civilians,^71^ and among military patients undergoing knee replacement before age 50, 74.3% had a prior ligamentous, meniscal, or chondral injury, a far higher post-traumatic share than in civilian practice.^72^ More than one in three veterans has arthritis,^73^ and veterans also carry elevated rates of cardiovascular disease, diabetes, stroke, cancer, and chronic obstructive pulmonary disease, each of which raises lifetime surgical and anesthetic exposure.^74^ In contact sport, anterior cruciate ligament reconstruction is concentrated in collision athletes, peaks in adolescence, and is frequently followed by further procedures,^75^ so each operation layers another anesthetic exposure on a reserve account already drawn down by repetitive head impact. The convergence of the highest reserve depletion with the highest surgical-encounter rate, in the same patients and at ages below conventional perioperative screening thresholds, is the structural reason to measure reserve early in these groups.

The military and veteran health systems are also unusually well positioned to act on such measurement. Their integrated, system-level structure could operationalize a self-administered pre-surgical reserve assessment at scale and pair it with the modifiable-domain optimization the instrument surfaces, turning a measurement into a program. Realizing this will require evidence the present cohort cannot supply: because it does not include a meaningful number of military or contact-sport participants, characterizing the NSRI in these populations and linking baseline reserve to recovery through the PSNRI, is a defined next step rather than a current finding. Building that prospective, population-specific dataset is a priority for the program’s growing research base.

## 5. Conclusion

In this large real-world cohort, NSRI scores were distributed across multiple interpretation bands, suggesting that the instrument captured variation rather than placing most respondents into a single category. The domains also appeared to contribute different information, which is consistent with the NSRI’s formative structure. In that context, the modest internal consistency and low inter-domain correlations are not unexpected. These cross-sectional findings describe the instrument’s behavior in this cohort and support the next step of prospective, outcome-anchored evaluation. The NSRI measures modifiable areas of neurologic reserve that may be strengthened before surgery; it does not diagnose disease or predict individual outcomes.

## Supporting information

Strobe Checklist

## 6. Declarations

### 6.3 Ethics and informed consent

This report is a secondary analysis of existing de-identified data from a commercial, self-administered digital health assessment. Before completing any item, every respondent agreed to the assessment’s participant information and consent statement, which disclosed that de-identified, aggregated responses may be used for research. WCG IRB determined on 6 November 2026 that this research is exempt under 45 CFR 46.104(d)(4) (tracking number 20264149; protocol Version 1.0, 2 November 2026). No additional consent was required under this exemption. The planned prospective study will undergo separate IRB review.

### 6.4 Data availability

The NSRI scoring algorithm, item weights, domain rescaling constants, and the Bottleneck Index are proprietary trade secrets of Beyond Brain Health and are not available for release. De-identified, aggregate summary data may be made available on reasonable request, subject to the removal of all scoring formula and weighting information. No individual-level data are shared or deposited.

### 6.5 Use of artificial intelligence

Large language model tools were used to assist with drafting and editing the language of this manuscript and to support analysis planning and the writing of analysis code. These tools received only aggregate statistics; no record-level data were provided to any AI platform. All analyses were run locally in Python as described in the Methods, and the author reviewed and verified all content.

### 6.6 Author contributions

S.B. conceived and designed the NSRI, directed data collection, performed and supervised the analysis, and wrote the manuscript.

## 6.7 Acknowledgments

Elizabeth Varkiani, PhD, neuropsychologist (psychometric methods and tables), and Laura Lepczyk, DO, anesthesiologist (clinical framing and claims language), members of the Beyond Brain Health advisory board, serve as independent reviewers under the study’s Conflict of Interest Management Plan and review the final tables and manuscript against the protocol’s analysis plan before dissemination. Both are unpaid, hold no financial interest in Beyond Brain Health, LLC or BrainSafe Holdings, LLC, and received no record-level data. Josue Valencia served as data custodian and prepared the de-identified analytic dataset.

