## Supplementary Table for "Psychometric Characterization of a Preoperative Self-Report Index of Modifiable Neurologic Reserve: Secondary Analysis of Existing Data from the Neurologic Stress & Recovery Index (NSRI) V2.5 Characterization Cohort of Adult Online Respondents"

### Supplementary Table S1. Item-level response distribution and missingness, NSRI™ V2.5 analytic cohort (n = 2,978)

Psychometric Characterization of a Preoperative Self-Report Index of Modifiable Neurologic Reserve: Secondary Analysis of Existing Data from the Neurologic Stress & Recovery Index™ (NSRI™) V2.5 Characterization Cohort of Adult Online Respondents. Sandra Bargeron, PA-C, CAA.

Percentages are of the full analytic cohort (n = 2,978). For select-all-that-apply items, each option is shown as the number and percentage of respondents who selected it; “missing or not shown” for those items is the number to whom the item was not displayed. Missing or not-shown counts reflect the questionnaire’s conditional display rules; no displayed item had 11 or more non-responses. Cells representing fewer than 11 respondents are suppressed (<11). Item numbers follow the questionnaire as presented to respondents. Items 1–7 (consent, name, email, age, sex, and free-text surgery type) are not shown: identifiers were removed before analysis, age and sex appear in Table 1, and free text was not analyzed. Response options are shown without scoring weights, which are proprietary.

| Item | Response | n | % |
| --- | --- | --- | --- |
| **8. When is your surgery scheduled?** | | | |
| | Not yet scheduled / Exploring | 1,705 | 57.3 |
| | 1–3 months | 399 | 13.4 |
| | Less than 2 weeks | 395 | 13.3 |
| | 2–4 weeks | 333 | 11.2 |
| | 3+ months | 146 | 4.9 |
| | Missing or not shown | <11 | — |
| **9. How long is your surgery expected to take?** | | | |
| | Unknown | 1,137 | 38.2 |
| | 1–3 hours | 1,004 | 33.7 |
| | Less than 1 hour | 424 | 14.2 |
| | 3–6 hours | 328 | 11.0 |
| | More than 6 hours | 85 | 2.9 |
| | Missing or not shown | <11 | — |
| **10. How well is your blood pressure controlled?** | | | |
| | My blood pressure is well controlled | 1,610 | 54.1 |
| | I don't have high blood pressure | 656 | 22.0 |
| | My blood pressure is somewhat controlled | 592 | 19.9 |
| | I'm not sure | 68 | 2.3 |
| | My blood pressure is poorly controlled | 52 | 1.7 |
| | Missing or not shown | <11 | — |
| **11. Conditions (select all that apply)** (missing or not shown: <11) | | | |
| | Heart disease or heart failure | 390 | 13.1 |
| | Stroke or mini-stroke (TIA) | 147 | 4.9 |
| | Kidney disease | 182 | 6.1 |
| | Liver disease | 98 | 3.3 |
| | Autoimmune condition | 873 | 29.3 |
| | None of these | 1,611 | 54.1 |
| **12. Do you smoke, use tobacco products or vape?** | | | |
| | Never smoked | 2,055 | 69.0 |
| | Former smoker (quit more than 1 year ago) | 745 | 25.0 |
| | Current smoker | 110 | 3.7 |
| | Former smoker (quit within the past year) | 68 | 2.3 |
| | Missing or not shown | <11 | — |
| **13. Do you have diabetes or high blood sugar?** | | | |
| | No | 2,214 | 74.3 |
| | Prediabetes | 472 | 15.8 |
| | Yes — Type 2, well controlled | 227 | 7.6 |
| | Yes — Type 2, not well controlled | 51 | 1.7 |
| | Yes — Type 1 | 14 | 0.5 |
| | Missing or not shown | <11 | — |

| | | | |
| --- | --- | ---: | ---: |
| **14. Told you have insulin resistance, prediabetes, or metabolic syndrome?** | | | |
| | No | 1,951 | 65.5 |
| | Yes, I'm working on managing this now | 490 | 16.5 |
| | Yes, but it got better with diet and exercise | 305 | 10.2 |
| | I'm not sure | 232 | 7.8 |
| | Missing or not shown | <11 | — |
| **15. Do you have a thyroid problem?** | | | |
| | No thyroid problems | 1,727 | 58.0 |
| | Yes — underactive thyroid (hypothyroid) or Hashimoto's disease | 819 | 27.5 |
| | I'm not sure | 295 | 9.9 |
| | Yes — my thyroid was removed or treated, and I take thyroid medication | 110 | 3.7 |
| | Yes — overactive thyroid (hyperthyroid) or Graves' disease | 27 | 0.9 |
| | Missing or not shown | <11 | — |
| **16. Diagnosed with PCOS? (shown to female respondents only)** | | | |
| | No | 2,331 | 78.3 |
| | Yes | 181 | 6.1 |
| | I'm not sure | 103 | 3.5 |
| | Missing or not shown | 363 | 12.2 |
| **17. Adrenal insufficiency or daily steroids?** | | | |
| | No | 2,691 | 90.4 |
| | I'm not sure | 170 | 5.7 |
| | Yes — I have adrenal insufficiency | 74 | 2.5 |
| | Yes — I take steroids daily for another health condition | 43 | 1.4 |
| | Missing or not shown | <11 | — |
| **18. Vitamin B12 deficiency that caused nerve problems?** | | | |
| | No | 2,408 | 80.9 |
| | Yes — I had B12 deficiency but no nerve problems | 282 | 9.5 |
| | Yes — treatment was delayed more than 6 months after symptoms started | 187 | 6.3 |
| | Yes — treated within 6 months of when symptoms started | 101 | 3.4 |
| | Missing or not shown | <11 | — |
| **19. Ever told you had iron deficiency anemia?** | | | |
| | No | 1,809 | 60.7 |
| | Yes — as an adult | 768 | 25.8 |
| | Yes — when I was a child or teenager | 267 | 9.0 |
| | Yes — only during pregnancy | 134 | 4.5 |
| | Missing or not shown | <11 | — |
| **20. How is your cholesterol?** | | | |
| | My cholesterol is well managed or I've never had a problem | 1,056 | 35.5 |
| | My cholesterol is borderline or slightly elevated | 945 | 31.7 |
| | I take medication and my cholesterol is controlled | 626 | 21.0 |
| | My cholesterol is high and I'm not treating it | 274 | 9.2 |
| | I take medication but my cholesterol is not well controlled | 77 | 2.6 |
| | Missing or not shown | <11 | — |
| **21. High stress lasting several weeks or more?** | | | |
| | Yes, some high stress but I'm coping | 1,416 | 47.5 |
| | No, my stress has been manageable | 826 | 27.7 |
| | Yes, significant ongoing stress that is affecting my health | 736 | 24.7 |
| | Missing or not shown | <11 | — |
| **22. Diagnosed with cardiovascular disease?** | | | |
| | No | 2,526 | 84.8 |
| | Yes — resolved or well managed | 371 | 12.5 |
| | Yes — ongoing or poorly managed | 81 | 2.7 |
| | Missing or not shown | <11 | — |
| **23. Told you are obese (BMI 30 or higher)?** | | | |
| | No | 1,736 | 58.3 |
| | Yes — I'm working on managing my weight | 1,042 | 35.0 |
| | Yes — not currently managing | 200 | 6.7 |
| | Missing or not shown | <11 | — |
| **24. Ever had a stroke or mini-stroke (TIA)?** | | | |

| | | | |
|---|---|---:|---:|
| | No | 2,773 | 93.1 |
| | Yes — more than 1 year ago | 171 | 5.7 |
| | Yes — within the past year | 34 | 1.1 |
| | Missing or not shown | <11 | — |
| **25. Regularly take older, drowsy antihistamines?** | | | |
| | Rarely or never | 2,529 | 84.9 |
| | Once in a while (a few times per month) | 270 | 9.1 |
| | Yes, daily or most days | 99 | 3.3 |
| | Yes, a few times per week | 80 | 2.7 |
| | Missing or not shown | <11 | — |
| **26. Regularly take newer, non-drowsy antihistamines?** | | | |
| | No | 2,173 | 73.0 |
| | Yes | 805 | 27.0 |
| | Missing or not shown | <11 | — |
| **27. Take Mestinon or memory medications?** | | | |
| | No, I don't take any of these | 2,955 | 99.2 |
| | Yes — I take Mestinon (pyridostigmine) | 12 | 0.4 |
| | Yes — I take Aricept, Exelon, or Razadyne (memory medications) | 11 | 0.4 |
| | Missing or not shown | <11 | — |
| **28. Medications currently taken (select all that apply)** (missing or not shown: <11) | | | |
| | Benzodiazepines | 299 | 10.0 |
| | Sleep medications | 197 | 6.6 |
| | Nerve pain medications | 306 | 10.3 |
| | Opioid pain medications (daily or almost daily) | 206 | 6.9 |
| | Muscle relaxants | 275 | 9.2 |
| | Antipsychotics or mood stabilizers | 188 | 6.3 |
| | None of these | 2,035 | 68.3 |
| **29. Daily benzodiazepines for 3 months or longer, ever?** | | | |
| | No, I've never taken these regularly | 2,494 | 83.7 |
| | Yes, I stopped more than 3 years ago | 238 | 8.0 |
| | Yes, I stopped within the past year | 195 | 6.5 |
| | Yes, I stopped 1–3 years ago | 51 | 1.7 |
| | Missing or not shown | <11 | — |
| **30. Past chronic pain that has much improved or resolved?** | | | |
| | No — I never had chronic pain | 1,099 | 36.9 |
| | Yes — I had chronic pain for more than 5 years | 872 | 29.3 |
| | Yes — I had chronic pain for 1–5 years | 574 | 19.3 |
| | Yes — I had chronic pain for less than 1 year | 433 | 14.5 |
| | Missing or not shown | <11 | — |
| **31. Take pain medications regularly?** | | | |
| | No | 2,106 | 70.7 |
| | Yes — NSAIDs daily (ibuprofen, naproxen, etc.) | 458 | 15.4 |
| | Yes — other prescription pain medication | 414 | 13.9 |
| | Missing or not shown | <11 | — |
| **32. Chronic pain most days currently?** | | | |
| | No chronic pain | 1,125 | 37.8 |
| | Yes — moderate, somewhat managed | 878 | 29.5 |
| | Yes — mild, well managed | 776 | 26.1 |
| | Yes — severe, not well managed | 199 | 6.7 |
| | Missing or not shown | <11 | — |
| **33. Currently taking antidepressants or anti-anxiety medications?** | | | |
| | No | 2,089 | 70.1 |
| | Yes — and they are helping well | 747 | 25.1 |
| | Yes — but not working well | 142 | 4.8 |
| | Missing or not shown | <11 | — |
| **34. Hours of sleep per night** | | | |
| | 6–7 hours | 1,052 | 35.3 |
| | 7–9 hours | 1,032 | 34.7 |
| | 5–6 hours | 598 | 20.1 |

| | | | |
|---|---|---:|---:|
| | Less than 5 hours | 236 | 7.9 |
| | More than 9 hours | 60 | 2.0 |
| | Missing or not shown | <11 | — |
| **35. Sleep quality** | | | |
| | Fair — sometimes rested | 1,141 | 38.3 |
| | Good — usually rested | 1,073 | 36.0 |
| | Poor — rarely feel rested | 379 | 12.7 |
| | Very good — I feel rested and restored | 218 | 7.3 |
| | Very poor — almost never feel rested | 167 | 5.6 |
| | Missing or not shown | <11 | — |
| **36. Sleep apnea** | | | |
| | No | 1,931 | 64.8 |
| | Yes — using CPAP/BiPAP and it's well controlled | 366 | 12.3 |
| | Suspected but not tested | 355 | 11.9 |
| | Yes — but I don't use a CPAP or treatment | 260 | 8.7 |
| | Yes — using CPAP/BiPAP but still having symptoms | 66 | 2.2 |
| | Missing or not shown | <11 | — |
| **37. Shift work or frequently changing sleep schedule** | | | |
| | No | 2,657 | 89.2 |
| | Occasionally | 217 | 7.3 |
| | Regularly (at least half the time) | 60 | 2.0 |
| | Always / most of the time | 44 | 1.5 |
| | Missing or not shown | <11 | — |
| **38. Trouble falling or staying asleep** | | | |
| | A few times per month | 930 | 31.2 |
| | Several times per week | 731 | 24.5 |
| | Rarely or never | 699 | 23.5 |
| | Almost every night | 618 | 20.8 |
| | Missing or not shown | <11 | — |
| **39. Use of sleep aids** | | | |
| | No | 2,032 | 68.2 |
| | Every night or almost every night | 495 | 16.6 |
| | Occasionally (less than once a week) | 294 | 9.9 |
| | Several times a week | 157 | 5.3 |
| | Missing or not shown | <11 | — |
| **40. Days per week of 30+ minutes moderate exercise** | | | |
| | Less than 1 day | 1,042 | 35.0 |
| | 3–4 days | 722 | 24.2 |
| | 1–2 days | 708 | 23.8 |
| | 5 or more days | 506 | 17.0 |
| | Missing or not shown | <11 | — |
| **41. Typical diet** | | | |
| | Good — balanced with occasional processed foods | 1,714 | 57.6 |
| | Excellent — mostly whole foods, vegetables, lean proteins | 657 | 22.1 |
| | Fair — regular processed or fast food, limited vegetables | 544 | 18.3 |
| | Poor — mostly processed or fast food | 63 | 2.1 |
| | Missing or not shown | <11 | — |
| **42. Hours per day sitting or sedentary** | | | |
| | 4–6 hours | 1,132 | 38.0 |
| | Less than 4 hours | 747 | 25.1 |
| | 6–8 hours | 646 | 21.7 |
| | More than 8 hours | 453 | 15.2 |
| | Missing or not shown | <11 | — |
| **43. Daily water intake** | | | |
| | 5–7 glasses | 1,044 | 35.1 |
| | 3–4 glasses | 775 | 26.0 |
| | 8 or more glasses (64+ oz) | 741 | 24.9 |
| | Less than 3 glasses | 418 | 14.0 |
| | Missing or not shown | <11 | — |

| | | | |
|---|---|---:|---:|
| **44. Alcoholic drinks in a typical week** | | | |
| | I don't drink alcohol | 2,012 | 67.6 |
| | 1–7 drinks per week | 870 | 29.2 |
| | 8–14 drinks per week | 75 | 2.5 |
| | More than 14 drinks per week | 21 | 0.7 |
| | Missing or not shown | <11 | — |
| **45. Highest level of education completed** | | | |
| | Graduate or professional degree | 958 | 32.2 |
| | Some college or 2-year degree | 884 | 29.7 |
| | 4-year college degree | 853 | 28.6 |
| | High school diploma or GED | 258 | 8.7 |
| | Less than high school | 25 | 0.8 |
| | Missing or not shown | <11 | — |
| **46. Mental stimulation of main occupation or daily activity** | | | |
| | Highly stimulating — complex problem-solving or creative work daily | 1,301 | 43.7 |
| | Moderately stimulating | 898 | 30.2 |
| | Retired or not working — minimal daily mental challenge | 350 | 11.8 |
| | Somewhat stimulating | 306 | 10.3 |
| | Low stimulation — mostly routine tasks | 123 | 4.1 |
| | Missing or not shown | <11 | — |
| **47. Speak two or more languages fluently?** | | | |
| | No | 2,618 | 87.9 |
| | Yes — two or more languages | 360 | 12.1 |
| | Missing or not shown | <11 | — |
| **48. Social connections** | | | |
| | Strong — regular meaningful contact with friends, family, or community | 1,238 | 41.6 |
| | Moderate — some meaningful social contact | 1,147 | 38.5 |
| | Limited — mostly isolated | 491 | 16.5 |
| | Very isolated — little to no social contact | 102 | 3.4 |
| | Missing or not shown | <11 | — |
| **49. Overall emotional wellbeing** | | | |
| | Good — mostly positive, resilient | 1,368 | 45.9 |
| | Fair — some emotional challenges, managing okay | 1,246 | 41.8 |
| | Poor — significant emotional distress | 266 | 8.9 |
| | Very poor — severe depression, anxiety, or trauma | 98 | 3.3 |
| | Missing or not shown | <11 | — |
| **50. Significant musical, artistic, or other creative training?** | | | |
| | No | 1,481 | 49.7 |
| | Yes — some training | 1,032 | 34.7 |
| | Yes — extensive training (years of dedicated practice) | 465 | 15.6 |
| | Missing or not shown | <11 | — |
| **51. Ever had surgery before?** | | | |
| | Yes | 2,797 | 93.9 |
| | No, or I've never had surgery | 181 | 6.1 |
| | Missing or not shown | <11 | — |
| **52. Recovery from anesthesia after most recent surgery (shown if prior surgery)** | | | |
| | No complications — recovered normally | 1,817 | 61.0 |
| | Mild — nausea, vomiting, grogginess beyond 24 hours | 606 | 20.3 |
| | Moderate — confusion, delirium, or memory issues lasting days | 270 | 9.1 |
| | Severe — delirium lasting more than a week, or permanent changes | 104 | 3.5 |
| | Missing or not shown | 181 | 6.1 |
| **53. Significant head injury, concussion, or traumatic brain injury?** | | | |
| | No | 1,981 | 66.5 |
| | Yes — 1 concussion, fully recovered | 635 | 21.3 |
| | Yes — multiple concussions | 256 | 8.6 |
| | Yes — moderate to severe TBI | 106 | 3.6 |
| | Missing or not shown | <11 | — |
| **54. Head impacts without a concussion diagnosis (select all; not shown if moderate to severe TBI)** (not shown to 106; 3.6%) | | | |

| | | | |
| --- | --- | ---: | ---: |
| | Hit where the brain felt it moved or shook | 408 | 13.7 |
| | Sudden blow to the head not seen coming | 1,045 | 35.1 |
| | Whiplash | 807 | 27.1 |
| | Regular soccer heading for a season or longer | 57 | 1.9 |
| | Years of contact sports | 81 | 2.7 |
| | Regular exposure to explosions, blasts, or heavy machinery | 98 | 3.3 |
| | None of these | 1,306 | 43.9 |
| **55. Most recent head impact (shown if any impact reported)** | | | |
| | More than 1 year ago | 1,414 | 47.5 |
| | 3 months to 1 year ago | 104 | 3.5 |
| | 2 weeks to 3 months ago | 30 | 1.0 |
| | Within the past 2 weeks | 18 | 0.6 |
| | Missing or not shown | 1,412 | 47.4 |
| **56. Saw it coming or caught off guard (shown if any impact reported)** | | | |
| | Caught off guard — didn't see it coming | 1,250 | 42.0 |
| | I saw it coming and braced myself | 222 | 7.5 |
| | I'm not sure | 94 | 3.2 |
| | Missing or not shown | 1,412 | 47.4 |
| **57. Immediate family member with dementia or cognitive decline before age 75?** | | | |
| | No | 2,021 | 67.9 |
| | Yes, one family member | 659 | 22.1 |
| | Yes, multiple family members | 217 | 7.3 |
| | Unknown / Adopted | 81 | 2.7 |
| | Missing or not shown | <11 | — |
| **58. Times under general anesthesia** | | | |
| | 3–5 times | 1,200 | 40.3 |
| | 1–2 times | 694 | 23.3 |
| | 6–10 times | 671 | 22.5 |
| | More than 10 times | 279 | 9.4 |
| | Never / 0 | 134 | 4.5 |
| | Missing or not shown | <11 | — |
| **59. After previous surgeries (select all; not shown if never under general anesthesia)** (not shown to 134; 4.5%) | | | |
| | Prolonged grogginess beyond 24 hours | 578 | 19.4 |
| | Memory problems lasting weeks or longer | 509 | 17.1 |
| | Personality or behavioral changes noticed by others | 259 | 8.7 |
| | Difficulty concentrating for weeks | 566 | 19.0 |
| | Confusion or disorientation (delirium) | 218 | 7.3 |
| | None of these | 1,579 | 53.0 |
| | Don't remember / too young | 312 | 10.5 |
| **60. Diagnoses (select all that apply)** (missing or not shown: <11) | | | |
| | ADHD | 553 | 18.6 |
| | Anxiety disorder | 781 | 26.2 |
| | Depression | 936 | 31.4 |
| | PTSD | 555 | 18.6 |
| | Prior stroke or TIA | 160 | 5.4 |
| | Epilepsy or seizure disorder | 63 | 2.1 |
| | Parkinson's disease or other movement disorder | 55 | 1.8 |
| | None of the above | 1,345 | 45.2 |
| **61. Current hormonal life phase** | | | |
| | Postmenopausal (no period for 12+ months) | 1,626 | 54.6 |
| | Surgical menopause (ovaries removed) | 396 | 13.3 |
| | Not applicable (male / no uterus for other reason) | 344 | 11.6 |
| | Hysterectomy with ovaries intact (no periods but ovaries not removed) | 258 | 8.7 |
| | Perimenopause (irregular periods, symptoms) | 169 | 5.7 |
| | Premenopausal (still having regular periods) | 142 | 4.8 |
| | Unsure | 43 | 1.4 |
| | Missing or not shown | <11 | — |
| **62. Hormonal symptoms (select all; not shown if not applicable)** (not shown to 344; 11.6%) | | | |
| | Hot flashes or night sweats | 639 | 21.5 |

| | | | |
|---|---|---:|---:|
| | Sleep disruption | 825 | 27.7 |
| | Brain fog, concentration, or word-finding problems | 1,332 | 44.7 |
| | Mood changes | 755 | 25.4 |
| | Irregular or changing cycles | 143 | 4.8 |
| | Stubborn weight gain | 1,225 | 41.1 |
| | Decreased libido or vaginal dryness | 1,182 | 39.7 |
| | Joint pain or muscle aches | 906 | 30.4 |
| | None of these | 462 | 15.5 |
| **63. Currently using hormone replacement therapy? (not shown if premenopausal or not applicable)** | | | |
| | No | 1,561 | 52.4 |
| | Yes, currently on HRT | 695 | 23.3 |
| | Previously but stopped | 236 | 7.9 |
| | Missing or not shown | 486 | 16.3 |
| **64. Connective tissue or autonomic diagnoses (select all that apply)** (missing or not shown: <11) | | | |
| | Ehlers-Danlos syndrome or hypermobility spectrum disorder | 154 | 5.2 |
| | POTS | 129 | 4.3 |
| | MCAS | 128 | 4.3 |
| | Other dysautonomia | 139 | 4.7 |
| | None of these | 2,630 | 88.3 |
| **65. Time for autonomic symptoms to return to normal after past surgeries (shown if prior surgery)** | | | |
| | A few days | 1,321 | 44.4 |
| | Doesn't apply to me — no past surgeries or I didn't have these symptoms | 823 | 27.6 |
| | 2–4 weeks | 251 | 8.4 |
| | Never fully got back to normal | 169 | 5.7 |
| | 1–3 months | 142 | 4.8 |
| | 6 months or longer | 91 | 3.1 |
| | Missing or not shown | 181 | 6.1 |
| **66. Autonomic symptoms noticed after past surgeries (select all; shown if prior surgery)** (not shown to 181; 6.1%) | | | |
| | Dizzy or faint when standing | 723 | 24.3 |
| | Heart racing or pounding | 402 | 13.5 |
| | Big swings in blood pressure | 202 | 6.8 |
| | Extreme tiredness for weeks | 689 | 23.1 |
| | Trouble controlling body temperature | 399 | 13.4 |
| | Told it was "just anxiety" | 256 | 8.6 |
| | None of these | 1,558 | 52.3 |
| **67. Neuroinflammatory infection history (select all that apply)** (missing or not shown: <11) | | | |
| | Lyme disease or other tick-borne illness | 227 | 7.6 |
| | PANS or PANDAS | 13 | 0.4 |
| | Chronic or reactivated Epstein-Barr virus | 271 | 9.1 |
| | Mycoplasma infection with brain or nerve symptoms | 17 | 0.6 |
| | Autoimmune encephalitis | 34 | 1.1 |
| | None of these | 2,524 | 84.8 |
