## Supplementary material for "Psychometric Characterization of a Preoperative Self-Report Index of Modifiable Neurologic Reserve: Secondary Analysis of Existing Data from the Neurologic Stress & Recovery Index (NSRI) V2.5 Characterization Cohort of Adult Online Respondents": Strobe Checklist

### STROBE Statement — Checklist of items for cross-sectional studies

Locations are given as manuscript section (§) and page number in the submitted PDF.

| Item No. | Section/Topic | Recommendation | Reported in |
|---|---|---|---|
| **TITLE AND ABSTRACT** | | | |
| 1 | Title and abstract | (a) Indicate the study's design with a commonly used term in the title or the abstract | Title (secondary analysis of existing data); Abstract, Methods (cross-sectional) — p. 1 |
| | | (b) Provide in the abstract an informative and balanced summary of what was done and what was found | Abstract — p. 1 |
| **INTRODUCTION** | | | |
| 2 | Background/rationale | Explain the scientific background and rationale for the investigation being reported | §1.1–1.4 — pp. 2–6 |
| 3 | Objectives | State specific objectives, including any prespecified hypotheses | §1.5 — pp. 6–7 |
| **METHODS** | | | |
| 4 | Study design | Present key elements of study design early in the paper | §2.1 — p. 7 |
| 5 | Setting | Describe the setting, locations, and relevant dates, including periods of recruitment, exposure, follow-up, and data collection | §2.2 (platform, recruitment channels, 19 March–28 June 2026) — p. 7 |
| 6 | Participants | (a) Give the eligibility criteria, and the sources and methods of selection of participants | §2.3, §2.9 — pp. 7, 10 |
| 7 | Variables | Clearly define all outcomes, exposures, predictors, potential confounders, and effect modifiers. Give diagnostic criteria, if applicable | §2.6–2.8 (composite, bands, domains, Bottleneck Index contributors, head-trauma definition) — pp. 9–10 |
| 8 | Data sources/measurement | For each variable of interest, give sources of data and details of methods of assessment (measurement). Describe comparability of assessment methods if there is more than one group | §2.2, §2.5–2.6, §2.12 (instrument, scoring, score reconstruction) — pp. 7–9, 11–12 |
| 9 | Bias | Describe any efforts to address potential sources of bias | §2.3 (self-selection), §2.11 (completers only), §2.12 (scoring audit and correction), §4.6 — pp. 7, 11–12, 21 |
| 10 | Study size | Explain how the study size was arrived at | Fixed by the existing de-identified dataset; all completers in the collection window included — §2.4, §2.9, §3.1 — pp. 7–8, 10, 12 |
| 11 | Quantitative variables | Explain how quantitative variables were handled in the analyses. If applicable, describe which groupings were chosen and why | §2.6 (interpretation bands), §2.10, §3.8–3.9 (contributor counts, age bands) — pp. 9–11, 16–18 |
| 12 | Statistical methods | (a) Describe all statistical methods, including those used to control for confounding | §2.10 — pp. 10–11 |
| | | (b) Describe any methods used to examine subgroups and interactions | §2.10 (sex, age band, pending-procedure subgroup); §2.6 (interaction penalties) — pp. 9–11 |
| | | (c) Explain how missing data were addressed | §2.11; Supplementary Table S1 — p. 11 |
| | | (d) If applicable, describe analytical methods taking account of sampling strategy | Not applicable: non-probability (self-selected) sample, analyzed descriptively — §2.3 — p. 7 |
| | | (e) Describe any sensitivity analyses | §2.11 (contradictory-response records; frailty-field review) — p. 11 |
| **RESULTS** | | | |
| 13 | Participants | (a) Report numbers of individuals at each stage of study — eg numbers potentially eligible, examined for eligibility, confirmed eligible, included in the | §3.1 (n = 2,978 completers analyzed) — p. 12 |

| | | | |
|---|---|---|---|
| | | study, completing follow-up, and analysed | |
| | | (b) Give reasons for non-participation at each stage | §2.11 (partial responses excluded; rationale for not reporting a completion proportion) — p. 11 |
| | | (c) Consider use of a flow diagram | Not provided: initiated-session counts not available for the fixed analytic export (§2.11) — p. 11 |
| 14 | Descriptive data | (a) Give characteristics of study participants (eg demographic, clinical, social) and information on exposures and potential confounders | §3.2, Table 1 — pp. 12–13 |
| | | (b) Indicate number of participants with missing data for each variable of interest | §2.11; Supplementary Table S1 — p. 11 |
| 15 | Outcome data | Report numbers of outcome events or summary measures | §3.3–3.4, Tables 2–3 — p. 13 |
| 16 | Main results | (a) Give unadjusted estimates and, if applicable, confounder-adjusted estimates and their precision (eg, 95% confidence interval). Make clear which confounders were adjusted for and why they were included | §3.3–3.10, Tables 2–12 (unadjusted descriptive estimates; 95% CIs for prevalences, effect sizes, and correlations) — pp. 13–19 |
| | | (b) Report category boundaries when continuous variables were categorized | §2.6, Table 2 (bands); Table 11 (age bands) — pp. 9, 13, 18 |
| | | (c) If relevant, consider translating estimates of relative risk into absolute risk for a meaningful time period | Not applicable: no outcome or risk estimates |
| 17 | Other analyses | Report other analyses done — eg analyses of subgroups and interactions, and sensitivity analyses | §3.6–3.10 (contributor carriage, co-occurrence, sex, age, pending procedure); §2.11 (sensitivity analyses); Supplementary Table S1 — pp. 11, 14–19 |
| **DISCUSSION** | | | |
| 18 | Key results | Summarise key results with reference to study objectives | §4.1 — p. 19 |
| 19 | Limitations | Discuss limitations of the study, taking into account sources of potential bias or imprecision. Discuss both direction and magnitude of any potential bias | §4.6 — p. 21 |
| 20 | Interpretation | Give a cautious overall interpretation of results considering objectives, limitations, multiplicity of analyses, results from similar studies, and other relevant evidence | §4.2–4.4, §4.7, §5 — pp. 19–23 |
| 21 | Generalisability | Discuss the generalisability (external validity) of the study results | §4.6 (self-selected, predominantly female, older, completers only), §3.9 — pp. 17–18, 21 |
| **OTHER INFORMATION** | | | |
| 22 | Funding | Give the source of funding and the role of the funders for the present study and, if applicable, for the original study on which the present article is based | §6.1; conflicts of interest §6.2 — p. 23 |

Checklist items from: von Elm E, Altman DG, Egger M, Pocock SJ, Gøtzsche PC, Vandenbroucke JP; STROBE Initiative. The Strengthening the Reporting of Observational Studies in Epidemiology (STROBE) statement: guidelines for reporting observational studies. Lancet. 2007;370(9596):1453-1457. Available at www.strobe-statement.org.
